# Adherence to the Mediterranean diet and risk of breast cancer: a genome-wide association and Mendelian randomization study

**DOI:** 10.64898/2026.11.28.26367543

**Authors:** Ge Chen, Sam Leary, Angeliki Papadaki, Harry Green, Tom Dudding

## Abstract

**Background:** The Mediterranean diet (MD) is a plant-based dietary pattern associated with various health benefits, including reduced risk of breast cancer (BC). However, the causal effect of adherence to the MD remains challenging to assess. Mendelian randomization (MR) uses genetic variants reliably associated with an exposure of interest as an instrumental variable to infer causality with an outcome. Variants reliably associated with adherence to a MD have not yet been identified.

**Objective:** To identify genetic variants associated with adherence to the MD and explore its causal effect on BC risk.

**Methods:** A genome-wide association study (GWAS) was conducted using UK Biobank data to identify genetic variants associated with adherence to the MD, assessed using an MD score derived from food frequency questionnaire data. An observational phenome-wide association study (PheWAS) and an MR-PheWAS were performed to assess the suitability of the identified genetic variants as instruments for MR analyses. One-sample and two-sample MR analyses investigated the potential causal association between MD adherence and BC risk.

**Results:** The GWAS identified 16 genetic variants. The genetic instrument, constructed from these variants, was strongly associated with food preference phenotypes reflecting key features of adherence to the MD, and appeared less susceptible to confounding than the observational MD score, as suggested by the PheWAS and MR-PheWAS findings. However, potential biases relating to population structure, winner’s curse, measurement error, and horizontal pleiotropy cannot be ruled out. Both MR analyses suggested that higher MD adherence might reduce overall BC risk, with possible reductions in oestrogen receptor-positive and -negative BC in two-sample MR.

**Conclusions:** Our study provides evidence of a potential causal link between adherence to the MD and BC risk, consistent with previous observational studies. Future research using larger datasets is needed to improve the genetic instrument and account for potential biases in currently available data.

## Introduction

The Mediterranean diet (MD) is defined as a plant-based dietary pattern (but not vegetarian or vegan), which is characterised by high intake of olive oil and plant foods (such as fruits, vegetables, non-refined cereals, legumes and nuts), low-to-moderate intake of dairy products, fish and poultry, moderate intake of alcohol, and low intake of red meat and sweets (1). This definition of the MD aimed to achieve a precise minimum description of this dietary pattern, and reflects the traditional typical features of dietary patterns in Crete, Greece and Southern Italy (2, 3). An investigation that focuses on a dietary pattern such as the MD may better reflect overall dietary quality and eating habits, since foods are normally consumed in a multivariate pattern rather than in isolation, and therefore present more applicable evidence of the association between dietary intake and health outcomes, and a better opportunity for translation into public health guidelines (4, 5).

The MD has been associated with various health benefits in the general population, including reducing the risk of female breast cancer (BC) (6), which is the most commonly diagnosed cancer in women (7). A recent umbrella review of 11 systematic reviews with (n = 5) and without a meta-analysis (n = 6) reported that high adherence to the MD was associated with reduced BC risk, and the potential protective association was more consistent in postmenopausal women (6). However, a high quality systematic review included in this umbrella review synthesised evidence from 23 studies (cohort and case-control studies) and rated the certainty of the evidence to be low (8). This systematic review showed that a high level of adherence to the MD reduces BC risk by 6% (risk ratio (RR): 0.94, 95% confidence interval (CI): 0.90, 0.97), whereas the reduction was attenuated to null when excluding case-control studies (8). The low certainty of evidence might be attributable to the difficulty of estimating the causal effect of adherence to the MD in observational studies because of residual and/or unmeasured confounding factors. Additionally, although a randomised controlled trial (RCT) could be a solution for establishing causality, it is unlikely to be feasible to implement long-term to assess the effect of adherence to the MD across the life course.

Mendelian randomization (MR) is an application of instrumental variable analysis that uses genetic variants as the instrumental variables (IVs) of the exposure for causal inference (9). Compared with traditional observational studies, such as prospective cohort studies, MR has the advantage of reducing unobserved confounding that biases the association between the exposure of interest and the outcome by using a genetic instrument as the proxy of the exposure (10, 11). In addition, MR estimates the lifetime effect of the exposure, such as adherence to the MD, and the estimate is unlikely to be biased by reverse causation, because the genetic proxies for the exposure are present from conception (10, 11). Therefore, MR may improve the causal inference regarding the effect of adherence to the MD on BC risk.

In formal applications of MR, three core IV assumptions are required to hold for the MR estimate to be valid: (1) The IV is associated with the exposure of interest; (2) There are no confounders between the IV and the outcome, and; (3) The IV affects the outcome only through the exposure (9). Assumption 1 is testable, while assumptions 2 and 3 are only falsifiable (10, 11). Violation of assumption 2 is caused by genetic confounding (i.e. population structure), and can be controlled by restricting analyses to homogenous populations and adjusting for principal components (PCs) and other markers of population structure (10, 11). Violation of assumption 3 may bias the MR estimate due to horizontal pleiotropy, where the IV affects the outcome through a pathway other than that through the variable being proxied (in this case, adherence to the MD) (9–11). Such violations can be assessed by conducting MR sensitivity analysis under relatively different assumptions, such as MR Egger, but the assumptions cannot be proven to be truly held (12, 13). Phenome-wide association studies that test the associations between the exposure of interest (e.g. a genetic variant or a phenotypic trait) and a range of phenotypes (14, 15) can also be used to inform MR results and identify potential horizontal pleiotropic pathways.

To the best of our knowledge, there was no available genetic instrument for adherence to the MD at the time this study was conducted. Therefore, this study aimed to: (1) identify genetic variants associated with adherence to the MD using a genome-wide association study (GWAS); (2) assess the suitability of these variants as instruments for MR analyses using observational phenome-wide association studies (PheWAS) and MR-PheWAS; and (3) conduct an MR study to explore the causal effect of adherence to the MD on BC risk.

## Methods

### GWAS

#### Dataset and sample participants

UK Biobank (UKB) is a population-based prospective cohort study investigating a range of diseases. Around half a million participants living in the UK aged between 40 and 69 years old have been recruited since 2006. Health-related information (e.g. diet) and biological samples were collected (16). Ethical approval for the study was obtained from the North West Centre for Research Ethics Committee (11/NW/0382) (17), and written informed consent was obtained from all participants. Detailed information relating to UKB can be found on the study’s website (www.ukbiobank.ac.uk) and data showcase (biobank.ndph.ox.ac.uk/showcase).

#### Adherence to the Mediterranean diet in UK Biobank

Adherence to the MD was the exposure of interest, which is represented by a MD score for each participant in the UKB. Details of how the MD score was derived are presented in Supplementary material 1. Briefly, food intake data collected from food frequency questionnaires (FFQs) (16) were transformed into grams per day, adjusted for total energy intake using the nutrient density model method (18), then grouped into the components of the modified (due to data availability) relative MD score (rMED) (19), which were fruits, vegetables, cereals, fish and seafood, meat, dairy products and alcohol. For foods considered beneficial in the MD (i.e. fruits, vegetables, cereals, and fish and seafood), the adjusted food intake was divided into tertiles, and scores of 0, 1, 2 assigned to the first, second and third tertiles, respectively. For foods that are considered less beneficial in the MD (i.e. meat and meat products, and dairy products), a reverse score was given to the first, second and third tertiles of adjusted intake, respectively. Alcohol consumption was given a score of 2 if consumption was below the median, and 0 for non-consumers or if consumption was above the median. Therefore, a total MD score ranging from 0-14 points was generated. The MD score was generated using Stata version 18 (20). The standardised (z score) MD score was used in the GWAS and PheWAS analysis. A standardised MD score using 24h-recall data was also derived using the same method, but also including the components of legume intake and lipid ratio.

#### Genotyping quality control and imputation

The UKB study genotyped a total of 488,377 participants, including 49,950 using the UK Biobank Lung Exome Variant Evaluation (UK BiLEVE) Axiom Array and 438,427 using the Biosystems UK Biobank Axiom Array (17). Pre-imputation quality control included removing SNPs with MAF ≤1% and multiallelic SNPs, and phasing of genotype data by a modified version of the SHAPEIT2 algorithm (21, 22). Then the quality controlled genotype data were imputed using a combination of the UK10K haplotype panel (23) and Haplotype Reference Consortium (HRC) (24) as reference panels, and performed using IMPUTE2 algorithms (17, 25). Principal components analysis (PCA) was conducted using flashPCA (26) and, in total, 40 PCs were computed. The details regarding genotyping, pre-imputation quality control and imputation were reported in the publication of Bycroft et al (2018) (17).

The quality control filtering of UKB data was conducted as presented in the published protocol of UK Biobank Genetic Data: MRC-IEU Quality Control, version 2 (doi: 10.5523/bris.1ovaau5sxunp2cv8rcy88688v) (22). Based on these quality-controlled data, standard sample exclusions were applied in the EUR-like subset population in this study. Individuals with sex mismatch between genetic sex and self-reported sex or sex chromosome aneuploidy were identified as standard exclusions and removed from the GWAS analysis (22). Non-Europeans/Europeans were identified by an in-house k-means cluster analysis performed using the first 4 PC provided by UKB (22). The sample of non-White British/ White British individuals was further derived by self-reported ethnicity and PCA. Relatedness was derived using the KING toolset based on estimated kinship coefficients (27). An in-house algorithm was then applied to this sample and identified minimally related and highly related individuals to be removed from GWAS analysis (22). To restrict to a more homogeneous population for the GWAS, the analysis was limited to White British participants with individuals classified as non-White British excluded. The standard covariates including sex and genotyping array (i.e. chip) were derived for the adjustment in GWAS analysis. The imputed SNP level quality control was conducted by recalculating MAF and imputation info scores on the derived ‘European’ subset (22), and SNPs with MAF <1% were removed from the GWAS analysis.

#### GWAS analysis

A GWAS analysis was implemented on EUR-like individuals in UKB using the software PLINKv2.00 (28). In total, 12,370,749 genetic variants (SNPs from chromosomes 1–22 and X) were examined for associations with the standardised (z score) MD scores using linear regression. Covariates, including sex, genotyping array, and the first ten PCs (out of 40) supplied by UKB (17), were adjusted for in the regression model. A p value less than 5.0×10^−8^ was used to define strong genome-wide associations, referred to as genome-wide significant (29). The genomic inflation factor lambda (λ) was calculated to assess for possible inflation. Genomic control (30) was further undertaken due to λ suggesting inflation of population substructure (λ = 1.2058) (29). In genomic control, λ is used to divide the values of the test statistic of each SNP in GWAS and re-estimate the corresponding p value. These adjusted test statistics and p values in GWAS could then be used in subsequent analyses (30).

After GWAS analysis and genomic control adjustment, the genome-wide significant SNPs (P value less than 5.0×10^−8^) were identified. However, due to LD structure, multiple SNPs tend to be correlated with other nearby SNPs in a genomic region (29), essentially leading to multiple counting of genetic signals. To identify independent SNPs which can be used as the genetic instrument of adherence to the MD, clumping was performed to account for LD structure and identify one SNP to represent each genomic signal. The clumping r^2^ and site window were set at 0.001 and 250 kb respectively (i.e. SNPs within 250kb from an index SNP and with a r^2^ larger than 0.001 were removed).

To create the IV for adherence to MD, a weighted genetic score, sometimes referred to as a genetic risk score (GRS), was generated from the retained independent SNPs, with their effect estimates (i.e. beta) as weights, using PLINKv2.0 (28). The weighted GRS was calculated using hard-called genotypes, following PLINK’s allele-average scoring approach. Linear regressions were performed to test the strength of association between the IV and the standardised MD score generated from the FFQ and the 24h recall respectively.

#### PheWAS and MR-PheWAS

A PheWAS and a MR-PheWAS were used to assess the suitability of using the instrumental variable in MR analyses. The analyses of PheWAS and MR-PheWAS were conducted using PHESANT (15), a tool for performing phenome scan analysis in UKB. The function of this tool is published elsewhere (15). In the current study, PHESANT was used for testing associations of the observational trait (i.e. standardised MD score generated from the FFQ) and a range of UKB phenotypes (PheWAS), as well as associations of the genetic trait (i.e. IV: the GRS of the standardised MD score generated from the FFQ) and the same phenotypes (MR-PheWAS). Both analyses were conducted in the EUR-like subset after applying the standard sample exclusions and restricting the sample to participants with both observational and genetic trait data available (n = 462,542). To achieve this, each variable representing one or more phenotypes in UKB was coded by a rule-based system of PHESANT based on the type of the variable and sample size first (15). For example, each categorical variable with multiple categories was coded as a set of binary variables, and categories with less than 10 participants were removed from phenotypes (15). Then, statistical tests were performed based on the processed phenotype variable types (i.e. continuous variable - linear regression, ordered categorical variable -ordered logistic regression, unordered categorical variable - multinomial logistic regression, and binary variable - logistic regression) and sample size (phenotype with sample size fewer than 500 was removed) by PHESANT (15). The phenotype variables included in the analysis were derived from UKB assessment centre visits (e.g. sociodemographic, lifestyle and environment factors, physical measures, health and medical history), biological samples (e.g. blood, saliva and urine assays), online questionnaires (e.g. diet, pain, food preferences) and linkage data (e.g. cancer and death registries). In total, 16,232 variables were processed by PHESANT rule-based system to be used as outcomes in statistical analyses. For the PheWAS that used the observational MD score as the exposure, age, sex and assessment centre were accounted for as covariates. When using the IV as the exposure in MR-PheWAS, the first ten PCs were added as covariates alongside age, sex and assessment centre in the analyses. The strength of evidence was assessed after accounting for multiple testing using Bonferroni correction (0.05 was divided by the number of tests performed).

Furthermore, the associations of potential confounders between adherence to the MD and BC risk from PheWAS and MR-PheWAS were further checked. Confounders were selected based on existing knowledge and informed by previous studies, which included ethnicity (31), education level (32) (highest level of qualification), deprivation (32) (the Townsend Deprivation Index), smoking status (33, 34) , physical activity (33, 34) (summed metabolic equivalents (MET) minutes per week for all activity), body mass index (BMI) (34, 35), menopausal status (36), ever used hormone-replacement therapy (HRT) (37), ever taken oral contraceptive pill (38), alcohol drinker status (33, 34), and behaviour of cancer tumour (malignant, primary site).

## MR

### Breast cancer cases and controls

#### One-sample MR

Sample participants were restricted to women recorded as White British in UKB (22). Cancer cases were identified from UK cancer registry data (linked with UKB) by using the international Classification of Diseases (ICD) codes, including ICD 10 codes: C50 (Malignant neoplasm of breast) and D05 (Carcinoma in situ of breast), as well as ICD 9 codes: 174 (Malignant neoplasm of female breast) and 2330 (Carcinoma in situ of breast). Participants were excluded from the sample if they did not have dietary data recorded.

#### Two-sample MR

The Breast Cancer Association Consortium (BCAC) is an international consortium that aims to combine data from multiple studies to assess the genetic risks associated with breast cancer (39). The genetic data of BCAC were genotyped using iCOGS and OncoArray and initially imputed using the 1000 Genomes Project Phase 3 as the reference panel (39). We used summary statistics from a BCAC GWAS of breast cancer risk in women of European ancestry (40). This GWAS included 122,977 overall BC cases, 69,501 ER+ BC cases, 21,468 ER- BC cases and 105,974 controls (40). UKB was not included in the combined summary results from BCAC (40, 41), therefore it was unlikely that the two datasets used to conduct the two-sample MR overlapped.

### Instrumental variables of adherence to the MD

#### One-sample MR

Considering that the GWAS of adherence to the MD was conducted in the entire UKB White British population, and that the identified variants would also be used in future analyses of BC progression outcomes (not reported in this study), the effect sizes of the identified SNPs were reassessed, excluding participants identified as BC survivors (Supplementary material 2) to reduce the bias of exaggerated estimates of causal effects due to over-fitting (42, 43). The reassessed effect sizes of the identified SNPs were then used as weights to be combined into a GRS, which was used as the IV of the one-sample MR analysis. The strength of the IV was tested using F-statistics by linear regression of the GRS with the observational exposure (standardised MD score derived from the UKB FFQ) in the included UKB sample participants.

#### Two-sample MR

The identified SNPs and their weights from the original GWAS analysis (BC cases included) were used as the genetic instruments in the two-sample MR study. The F-statistics for each SNP were calculated from the SNP–exposure association as F=(beta/SE)^2, where beta and SE represent the effect estimate and its standard error of the SNP respectively. All palindromic SNPs were manually checked based on the effect allele frequency of all included SNPs and the deoxyribonucleic acid (DNA) strand direction (i.e. forward or reverse) of all non-palindromic SNPs between the exposure GWAS (UKB - adherence to the MD) and outcome GWASs (BCAC - BC risk). If all non-palindromic SNPs were consistently recorded on the same strand, the palindromic SNPs were included in the genetic instruments.

#### One-sample MR analysis

The one-sample MR analysis was conducted using the “ivreg” (44) R package to test the causal effect by the two-stage least squares (TSLS) (9, 45) approach. The standard TSLS was implemented in two stages: the first stage performed a regression of adherence to the MD on the IV of adherence to the MD to obtain the predicted values for each subject; the second stage regressed the outcome on the predicted values from the first stage to obtain the estimate of the causal effect (9, 45). The analysis was adjusted for age, the first ten principal components supplied by UKB and genotyping array in both stages.

#### Two-sample MR analysis

The “TwoSampleMR” R package (46) was used to conduct two-sample MR analyses. Firstly, the GWAS-identified SNPs of the exposure (adherence to the MD) were extracted from BCAC’s BC risk GWAS (40). If the instrument genetic variant was not available in the outcome GWASs summary results, the LD proxy SNP with minimum r^2^ at 0.8 was identified (46). Harmonisation was then performed in order to correct the direction of effect of each included SNP in the exposure and outcome GWASs. Meanwhile, as presented above, palindromic SNPs were checked and included if all non-palindromic SNPs were consistently recorded using the same DNA strand between the exposure and outcome GWASs. Following harmonisation, the Wald ratio of each included SNP (calculated as SNP effect estimate of the outcome divided by SNP effect estimates of the exposure) was meta-analysed (random effects model) using the IVW method, to obtain the causal effect estimate of adherence to the MD on the outcomes of BC risk.

### Sensitivity analysis

#### One-sample MR

Considering UKB was used to identify the SNPs associated with adherence to the MD and also undertake the MR analysis, the results of the MR analysis could be biased due to ‘winner’s curse’ (exaggerated associations between SNPs and the exposure) (47). To partly reduce the effect of winner’s curse, a sensitivity analysis was performed using an unweighted GRS as the IV in the one-sample MR analysis (47). Furthermore, if the MR-PheWAS result found any known confounders to be strongly associated with IV (i.e. if they passed the Bonferroni corrected threshold) in the whole UKB sample, the one-sample MR was performed with further adjustment for this factor as a covariate in sensitivity analysis, as the MR assumption is that the IV is expected to be independent from the confounders.

#### Two-sample MR

According to the assumption of MR and IVW, the causal estimates of IVW could be biased if horizontal pleiotropy is imbalanced (48). To account for potential horizontal pleiotropy, MR methods under different assumptions were also performed for each outcome to be compared with the results from IVW method for consistency. These included MR Egger (49), weighted median (50) and weighted mode (51). To investigate potential heterogeneity and horizontal pleiotropy, the Cochran’s Q statistics from IVW and intercept in MR Egger were checked for the indication of heterogeneity and directional of pleiotropy (48, 49). Furthermore, leave-one-out analyses were conducted to estimate heterogeneity between SNPs and identify influential SNP(s) that may have horizontal pleiotropic effects on the outcomes (46).

## Results

### Overview of adherence to the MD in the UKB

MD scores were derived from both the FFQ and 24-hour dietary recall among UKB participants with data available from the respective dietary assessment methods, with mean (SD) scores of 6.6 (2.5) (n = 501,529) and 8.2 (1.9) (n = 210,887), respectively. The standardised MD scores derived from the two dietary assessment methods were positively but weakly correlated (Pearson’s r = 0.318, 95% CI: 0.314–0.322, p < 0.01).

### GWAS

In total, 462,542 UKB participants had genotype data, covariate data and a derived MD score available and were initially included. After exclusions (i.e. non-White British, non-Europeans and highly or minimal relatedness), 336,949 participants were included in the GWAS analysis. The Manhattan plots and quantile-quantile (Q-Q) plots for the associations between genetic variants and adherence to the MD (standardised MD score derived from the FFQ), before and after conducting genomic control, are shown in Figure 1. After performing genomic control, the λ and the number of genome-wide significant SNPs were reduced from 1.2058 to 1.0022, and from 2,176 to 627, respectively.

**Figure 1.**
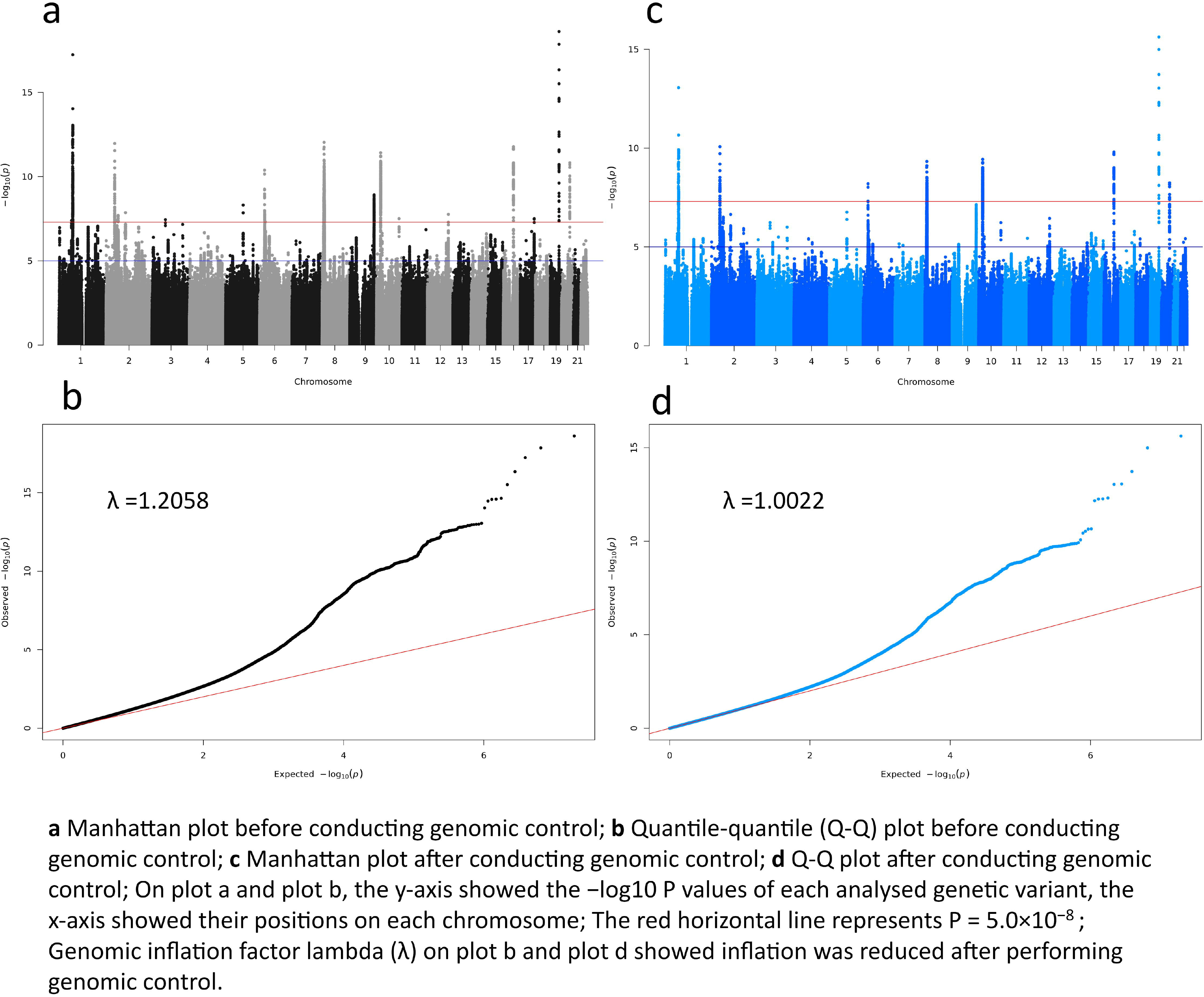
Manhattan plots and Q-Q plots.

There was a total of 16 independent SNPs identified as being strongly associated with adherence to the MD when using the standardised MD score derived from the FFQ, after the GWAS quality control. The strongest association was observed with SNP rs429358 located on chromosome 19, (ß: 0.03, 95% CI: 0.02, 0.04, p=2.4×10^-16^, effect allele frequency C = 0.16), indicating that each additional copy of the C allele was associated with a 0.03-standard-deviation higher MD score.

The IV of adherence to the MD was generated using the effect estimates ß presented in Table 1 as weights. The strength of the associations between IV and the standardised MD score derived from the FFQ and 24-hour recall were tested respectively (Supplementary material 3). There was a strong positive association with both standardised MD scores (Supplementary material 3), but the variation of adherence explained by the genetic instrument was very limited (FFQ: F: 334, R^2^: 0.07%; 24-hour recall: F: 40.6, R^2^: 0.01%). This indicates that although the genetic instrument was strongly associated with MD adherence statistically, it captured only a small proportion of the overall variation in dietary behaviour in the UKB population.

**Table 1.** Association results for genome-wide significant variants before and after genomic control.

| **SNP** | **CHR** | **A1** | **A0** | **A1_FREQ** | **BETA(**ß) | **95% CI** | **P value** | **P value (GC)** |
|---|---|---|---|---|---|---|---|---|
| rs429358 | 19 | C | T | 0.15649 | 0.0295 | (0.0230, 0.0359) | 2.45E-19 | 2.40E-16 |
| rs66495454 | 1 | GTCCT | G | 0.37851 | 0.0213 | (0.0165, 0.0262) | 5.84E-18 | 8.74E-14 |
| rs4650107 | 1 | C | T | 0.44565 | -0.0175 | (-0.0222, -0.0128) | 3.63E-13 | 3.42E-10 |
| rs9650651 | 8 | A | C | 0.41093 | 0.0173 | (0.0125, 0.0220) | 9.26E-13 | 4.73E-10 |
| rs540395 | 2 | C | A | 0.39280 | -0.0174 | (-0.0222, -0.0126) | 1.08E-12 | 8.47E-11 |
| rs1421085 | 16 | C | T | 0.40241 | 0.0171 | (0.0124, 0.0219) | 1.69E-12 | 1.59E-10 |
| rs10102807 | 8 | T | C | 0.38587 | -0.0172 | (-0.0220, -0.0124) | 2.30E-12 | 9.49E-10 |
| rs11395428 | 10 | C | CA | 0.29557 | -0.0181 | (-0.0233, -0.0130) | 3.83E-12 | 3.72E-10 |
| rs4841466 | 8 | T | C | 0.45937 | 0.0163 | (0.0116, 0.0210) | 1.23E-11 | 3.42E-09 |
| rs73288458 | 20 | G | C | 0.30995 | 0.0175 | (0.0124, 0.0226) | 1.52E-11 | 5.73E-09 |
| rs6980884 | 8 | C | A | 0.48034 | 0.0160 | (0.0113, 0.0207) | 2.68E-11 | 6.20E-09 |
| rs12256551 | 10 | C | A | 0.35328 | -0.0167 | (-0.0216, -0.0118) | 2.74E-11 | 1.86E-09 |
| rs9467505 | 6 | C | T | 0.14212 | -0.0226 | (-0.0293, -0.0159) | 4.15E-11 | 6.32E-09 |
| rs11986122 | 8 | G | C | 0.42504 | 0.0159 | (0.0112, 0.0207) | 4.85E-11 | 9.78E-09 |
| rs920047 | 8 | A | G | 0.48894 | -0.0156 | (-0.0204, -0.0109) | 1.23E-10 | 1.99E-08 |
| rs4841411 | 8 | G | C | 0.42967 | 0.0151 | (0.0104, 0.0199) | 3.41E-10 | 4.35E-08 |

SNP: single nucleotide polymorphism; CHR: chromosome, A1: effect allele, A0: reference allele, A1\_FREQ : effect allele frequency, 95% CI: 95% confidence interval; GC: genomic control

### PheWAS and MR-PheWAS

Following the process of phenotype variable coding and analysis by PHESANT, a total of 18,142 and 17,889 phenotypes were successfully tested in PheWAS and MR-PheWAS, respectively. In these performed tests, 17,671 phenotypes were analysed in both phenome scans. Bonferroni corrections for the strength of evidence (p value) were performed to account for multiple testing. The Bonferroni threshold was 2.76 × 10^−6^ (0.05/18,142) and 2.80 × 10^−6^ (0.05/17,889) for PheWAS and MR-PheWAS, respectively. The negative log_10_ transformed values (-log_10_ (2.76×10^−6^ ) ≈ 5.56 (observational PheWAS) and -log_10_ (2.80×10^−6^ ) ≈ 5.55(MR-PheWAS)) were used for presentation in figures.

#### Comparison between observational- and MR-PheWAS results

As shown in Figure 2 plot a, in the PheWAS which used the observational standardised MD score derived from the FFQ as the exposure, 1,456 phenotypes passed the Bonferroni corrected threshold. The top 50 strongly associated phenotypes are presented in Supplementary material 4. As expected, the most strongly associated phenotypes were related to food preference (Supplementary material 4), such as liking for extra virgin olive oil (ß: 0.21, 95% CI: 0.19, 0.21, p < 2.76 × 10^−6^). Notably, phenotypes considered as potential confounders of the association between adherence to the MD and BC risk were also identified as strongly associated with the observational MD score. As presented in Table 2, almost all potential confounders were identified as strongly associated phenotypes in the PheWAS analysis, such as education level (recorded as ‘Qualification’ in UKB, ß: -0.12, 95% CI: -0.13, -0.11, p < 2.76 × 10^−6^).

**Table 2.** Comparison between PheWAS and MR-PheWAS of associations for potential confounders in multivariable regression.

|  | **PheWAS** |  |  | **MR-PheWAS** |  |  |
| **Phenotype** | **beta** | **95% CI** | **p value** | **beta** | **95% CI** | **p value** |
|---|---|---|---|---|---|---|
| Body mass index (BMI) | -0.0960 | (-0.0990, -0.0931) | <2.76E-6<sup>#</sup> | 0.0147 | (0.0118, 0.0176) | 1.01E-23 |
| Townsend deprivation index at recruitment | -0.0358 | (-0.0386, -0.0330) | 1.06E-137 | -0.0023 | (-0.0050, 0.0004) | 0.0971 |
| Qualifications | -0.1208 | (-0.1292, -0.1124) | 5.38E-175 | -0.0066 | (-0.0146, 0.0014) | 0.1081 |
| Ever used hormone-replacement therapy (HRT) | -0.0252 | (-0.0343, -0.0161) | 6.18E-08 | -0.0009 | (-0.0098, 0.0080) | 0.8437 |
| Ethnic background* | na | na | 6.17E-66 | na | na | 8.26E-02 |
| Smoking status* | na | na | <2.76E-6<sup>#</sup> | na | na | 0.1734 |
| Had menopause | 0.0338 | (0.0160, 0.0517) | 0.0002 | 0.0104 | (-0.0075, 0.0283) | 0.2548 |
| Summed MET minutes per week for all activity | 0.1222 | (0.1189, 0.1255) | <2.76E-6<sup>#</sup> | 0.0007 | (-0.0025, 0.0039) | 0.6609 |
| Ever taken oral contraceptive pill | -0.0274 | (-0.0384, -0.0164) | 9.91E-07 | -0.0016 | (-0.0122, 0.0090) | 0.7685 |
| Behaviour of cancer tumour: Malignant, primary site | -0.0193 | (-0.0271, -0.0115) | 1.31E-06 | -0.0009 | (-0.0084, 0.0066) | 0.8074 |
| Alcohol drinker status* | Na | na | 2.58E-215 | na | na | 0.8199 |

95% CI: 95% confidence interval; MET: metabolic equivalent
\* For multinomial logistic regression, the overall test does not provide a single effect size (na), so only p values were presented to allow the strength of evidence for the association to be compared
<sup>#</sup> Extremely small P-values that could not be represented numerically by the statistical software are reported using Bonferroni threshold rather than as zero.

**Figure 2.**
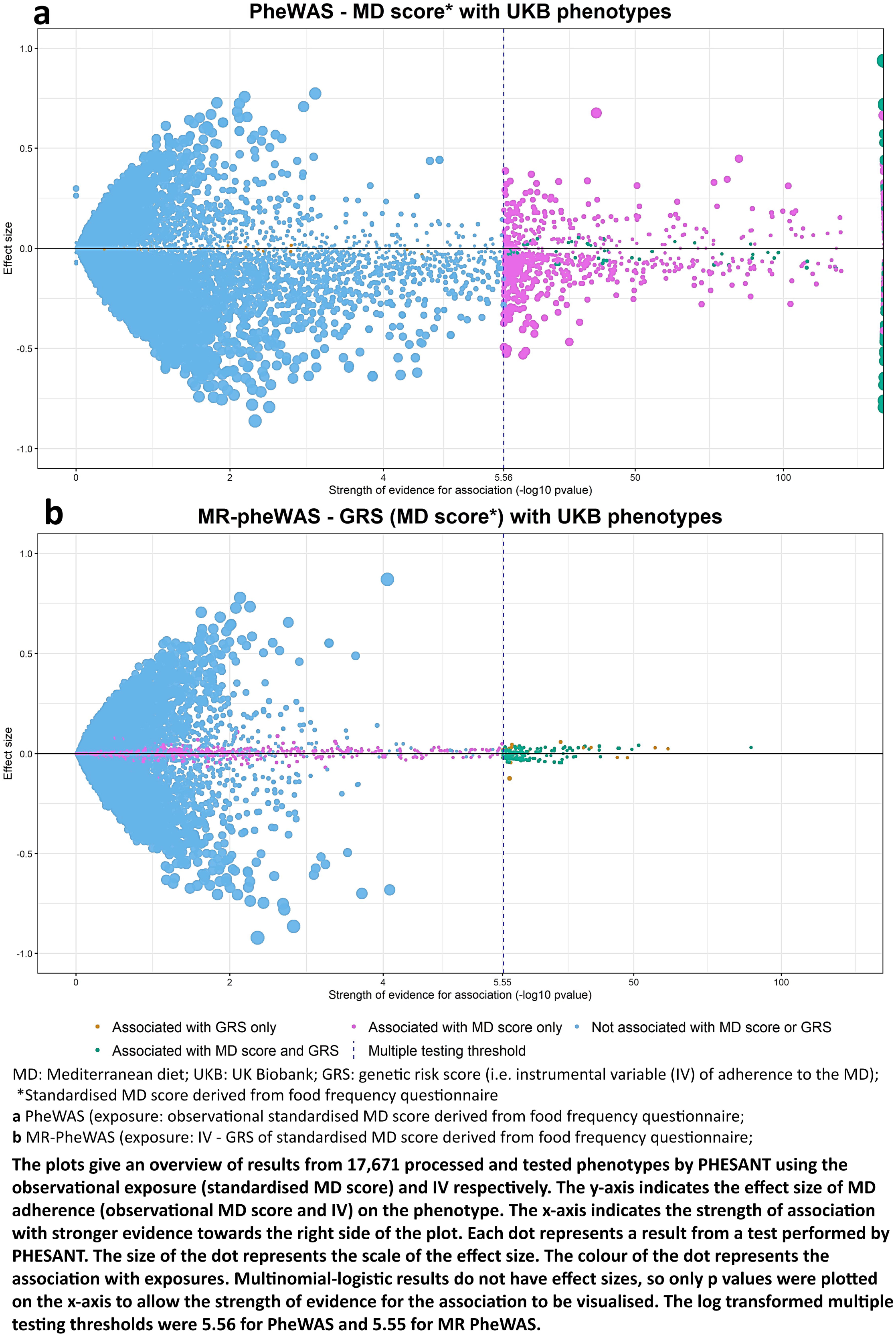
Comparison between observational and MR-PheWAS results.

Compared to the observational PheWAS, using the IV of adherence to the MD substantially reduced the number of associations across UKB phenotypes (Figure 2 plot b). There were 200 phenotypes found to be strongly associated with the genetic instrument, and the effect sizes of these phenotypes were attenuated (Supplementary material 5 and Figure 2 plot b), compared with the observational PheWAS. The majority of phenotypes that passed the Bonferroni corrected threshold in the observational PheWAS (depicted as pink dots in Figure 2) shifted to the left side of the threshold (no longer passed the Bonferroni threshold) in MR-PheWAS. Interestingly, all potential confounders between adherence to the MD and BC risk included in the phenotypes no longer passed the Bonferroni threshold in MR-PheWAS (Table 2), except BMI. For example, physical activity (recorded as ‘Summed MET minutes per week for all activity’ in UKB) was strongly associated with the observational MD score (ß: 0.12, 95% CI: 0.12, 0.13, p < 2.76 × 10^−6^), but no association was observed when testing with the IV (ß: 0.001, 95% CI: -0.003, 0.004, p = 0.66). A similar pattern was observed for self-reported ethnic background (Supplementary material 6). Although the analyses were restricted to the genetically defined EUR-like population, this classification was based on genetic principal components and therefore could include individuals who self-reported to have non-European or non-White ethnic backgrounds. Ethnic background was strongly associated with the observational MD score (p = 6.17 × 10^-66^), which may reflect cultural, socioeconomic and other environmental differences in dietary behaviour. In contrast, there was little evidence of an overall association between ethnic background and the IV in the MR-PheWAS after adjustment for the first 10 genetic principal components (p = 0.083).

##### Phenotypes associated with genetic instrument

In total, 200 phenotypes were strongly associated with the genetic instrument of adherence to the MD (GRS). They were categorised into different sub-categories and presented in plots (Figure 3 and Figure 4) to understand the potential for residual confounding in the genetic instrument. These sub-categories were diet-food intake ( Figure 3 plot a, n = 20), diet-food preference (Figure 3 plot b, n= 48), assay results/physical measures (Figure 4 plot a, n = 89), and other phenotypes (Figure 4 plot b, n = 43) respectively.

**Figure 3.**
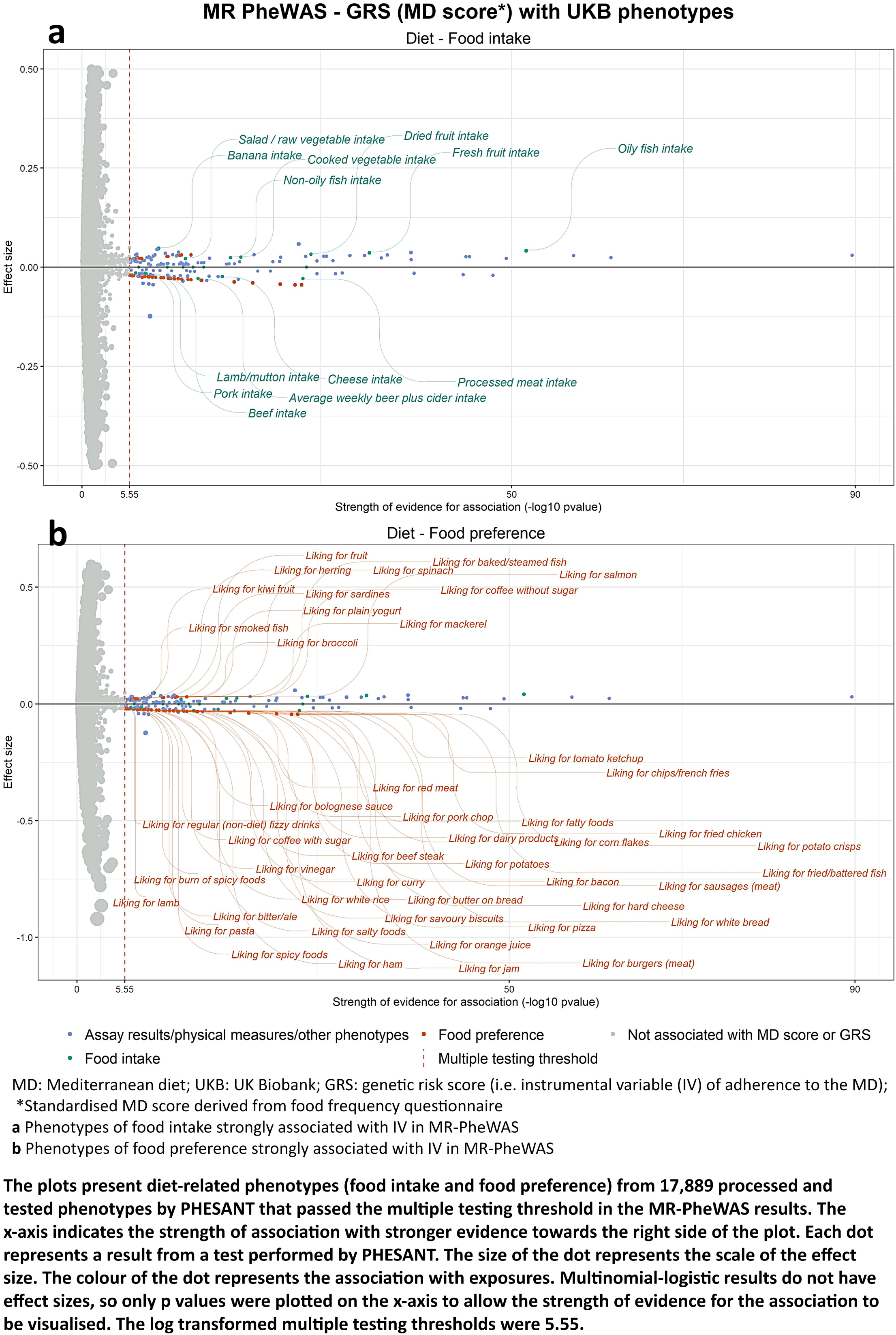
Associations of instrumental variable with diet-related phenotypes in UKB.

**Figure 4.**
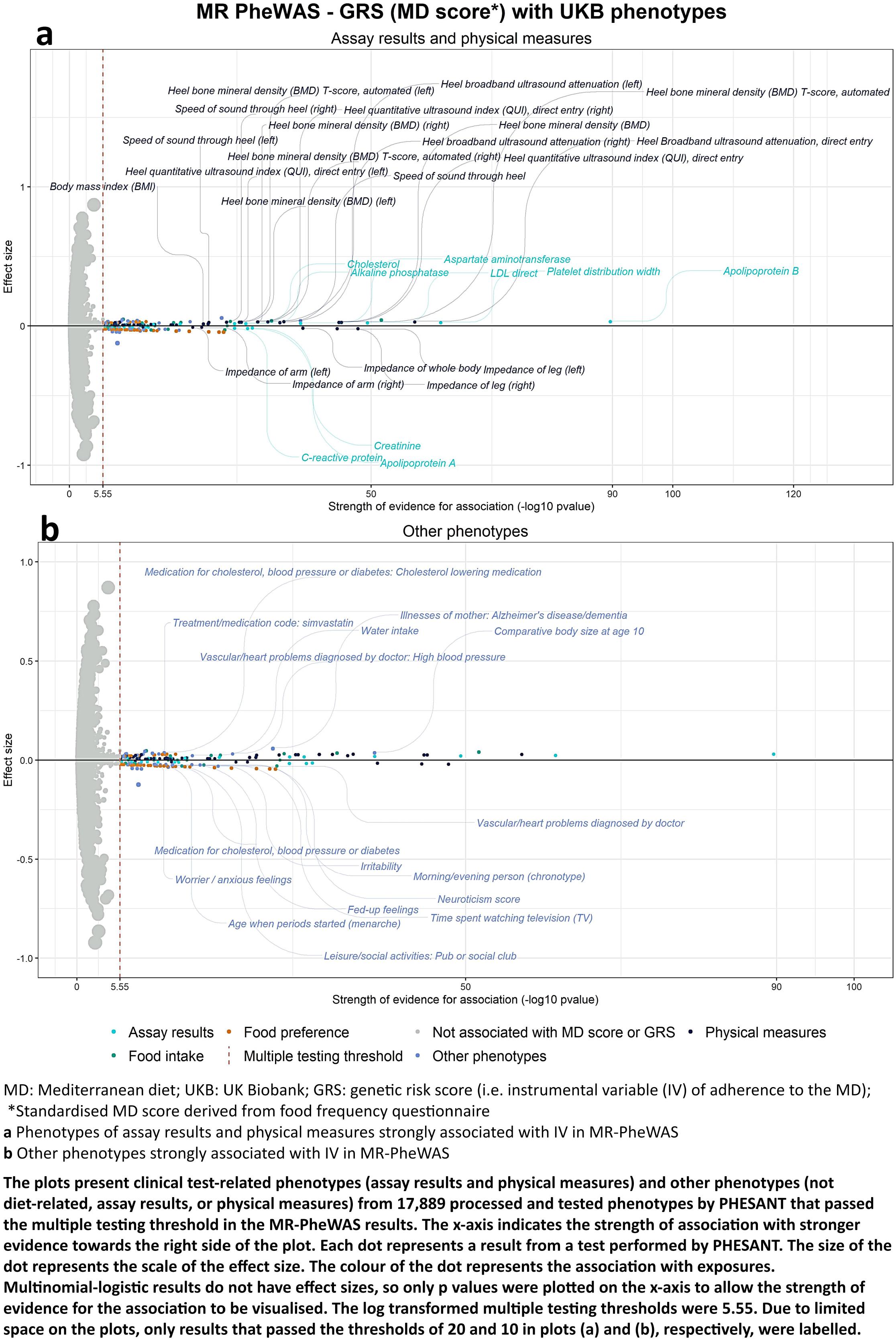
Associations of instrumental variable with clinical-test related phenotypes and other phenotypes in UKB.

All phenotypes used for generating MD scores from the FFQ and 24-hour recall were categorised as food intake (Figure 3 plot a). Dietary components which are considered ‘beneficial’ in the context of the MD, including fruits (dried and fresh), vegetables (salad/raw and cooked) and fish (oily and non-oily), were positively associated with the GRS. Negative associations with the GRS were found with MD components considered to be ‘less beneficial’, including meat (lamb/mutton, pork, beef and processed meat) and dairy products. Furthermore, beer and cider intake was found to be negatively associated with the GRS.

There were 48 phenotypes reflecting food preference that showed strong associations with the GRS (Figure 3 plot b), although they were not used for deriving the observational MD scores. The preferences that had positive associations included fruit, vegetables, fish and their sub-categories (e.g. kiwi fruit, spinach and salmon), as well as non-sugary foods (plain yogurt and coffee without sugar). The food preference phenotypes that negatively associated with GRS included the preference for red meat, dairy products and their sub-categories (e.g. lamb and hard cheese), as well as preferences for sugary foods (e.g. coffee with sugar), fat-rich foods (e.g. chips/French fries), salty foods, and white cereals (e.g. white bread).

Regarding phenotypes of assay results/physical measures, 26 blood assays, three urine assays, and 60 physical measure results passed the Bonferroni-corrected multiple testing threshold (Figure 4 plot a). The associations between GRS and the phenotypes in this category were, in general, stronger (with smaller p values) compared to the associations with diet-related and other phenotypes. Apolipoprotein B was found to be the strongest phenotype associated with the GRS among the 200 phenotypes that passed the multiple testing threshold (β: 0.03, 95% CI: 0.027, 0.033, p = 2.40 × 10^-90^). Apart from Apolipoprotein B, ten most strongly associated phenotypes that showed strong associations among all 200 phenotypes included ‘Platelet distribution width’, ‘Heel Broadband ultrasound attenuation,’ ‘LDL direct’, ‘Heel bone mineral density (BMD)’, ‘BMD T-score’, and ‘Heel quantitative ultrasound index’, ‘Impedance of leg (left)’ and ‘Impedance of whole body’.

Besides diet and assay results/physical measures related phenotypes, 43 other phenotypes across varied domains were also associated with the GRS (Figure 4 plot b). Phenotypes positively associated with the GRS in this category included early life factors (e.g. comparative body size at age 10), family history (e.g. illness of mother and father: Alzheimer’s disease/dementia), medications/health and medical history (e.g. cholesterol lowering medication and aspirin) and physical activity preference (exercise alone and work up a sweat). The negative associations included phenotypes of mental health/ psychosocial factors (e.g. irritability and mood swings), lifestyle factors (e.g. time spent watching television and playing computer games), sex-specific factors (age at menarche) and surgical operations (total cholecystectomy).

## MR

### One-Sample MR

In total, 232,292 female participants (White British) with 17,864 BC cases were included in the analyses. The IV (weighted GRS) was generated using the reassessed effect estimates for all included women and used as the genetic instrument in the analysis (Supplementary material 7). The strength of the association between adherence to the MD (F-statistic) and the weighted GRS and unweighted GRS was at 165.2 (R^2^: explaining 0.07% of the variance) and 122 (R^2^: explaining 0.05% of the variance), respectively. There was some evidence suggesting a protective effect of higher adherence to the MD on BC risk, such that a one standard deviation increase in the genetically predicted MD score corresponded to with an estimated 7 percentage-point reduction in BC risk (β = −0.07, 95% CI: −0.11 to −0.03; p = 0.001) (Figure 5 & Supplementary material 8). In sensitivity analysis, the results were consistent when further adjusted for BMI, but associations attenuated slightly and crossed the null when using the unweighted GRS (β = −0.03, 95% CI: −0.08 to 0.01, p = 0.180).

**Figure 5.**
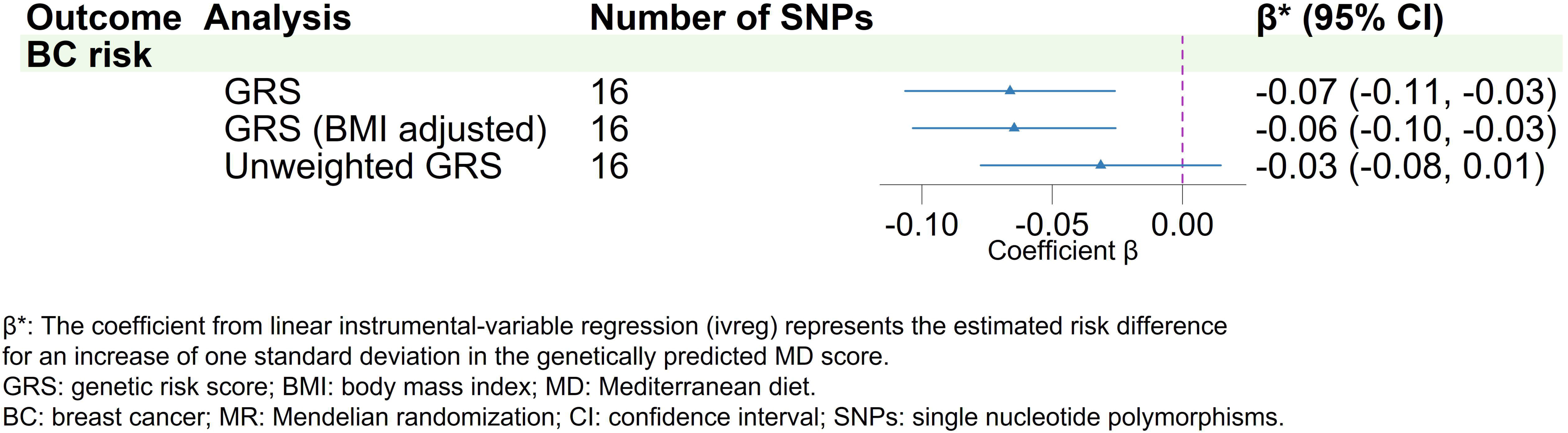
One-sample MR results for breast cancer risk.

### Two-sample MR

The F-statistics of included SNPs ranged from 39.43 to 80.84 (Supplementary material 7). Regarding overall BC risk and the subtypes of ER+ and ER- BC, there was evidence from the IVW method of a protective effect of adhering to the MD. Specifically, a one standard deviation increase in the genetically predicted MD score was associated with lower odds of overall BC by 66% (OR: 0.34, 95% CI: 0.18, 0.64, p < 0.001), ER+ BC by 69% (OR: 0.31, 95% CI: 0.15, 0.67, p = 0.002) and ER- BC by 55% (OR: 0.45, 95% CI: 0.21, 0.94, p = 0.03) (Figure 6 & Supplementary material 9 & Supplementary material 10). Results from the weighted median and weighted mode methods were consistent with the IVW method, although slightly attenuated (Figure 6 & Supplementary material 9 & Supplementary material 10). However, the associations tested by MR Egger regression for all BC risk outcomes were directionally inconsistent with the aforementioned MR methods, with wider CIs crossing the null (Figure 6 & Supplementary material 9 & Supplementary material 10). The MR Egger intercept showed weak directional pleiotropy for all BC risk outcomes (overall BC risk : intercept = -0.04, p = 0.27), ER+ BC risk (intercept = -0.05, p = 0.30) and ER- BC risk (intercept = -0.04, p = 0.39)) (Supplementary material 9). Furthermore, Cochran’s Q statistics showed high heterogeneity in all IVW and MR Egger tests (range from 63 to 165.5). Nevertheless, the leave-one-out analyses were generally consistent with the main IVW results (Figure 6 & Supplementary material 9 & Supplementary material 10).

**Figure 6.**
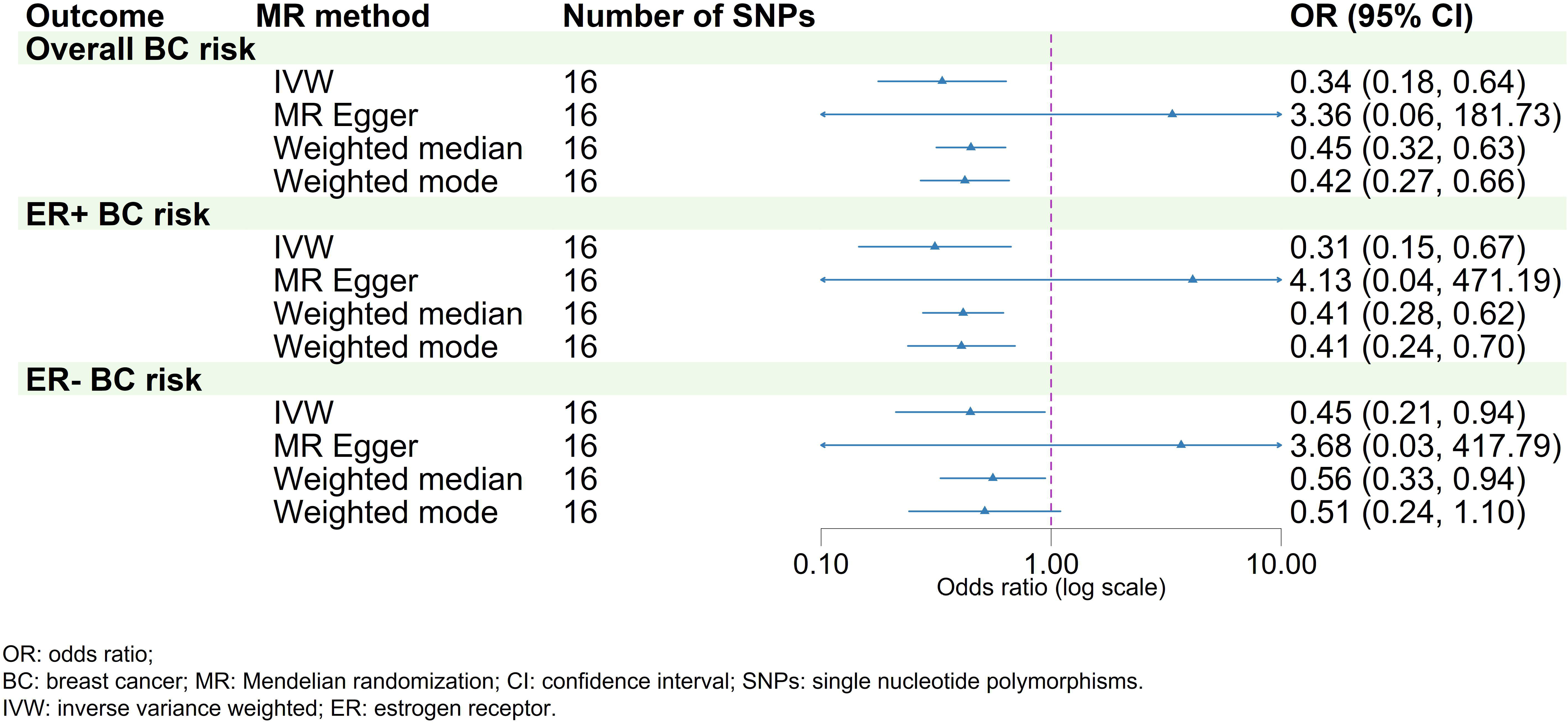
Two-sample MR results for breast cancer risk.

## Discussion

### Key findings

This study identified 16 genetic variants that were strongly associated with the standardised MD score derived from the FFQ in UKB participants. The genetic instrument (combined by identified genetic variants) showed a strong association with adherence to the MD and was more robust to confounding, which significantly reduced the number of associated phenotypes and attenuated their effect sizes. This evidence supports the suitability of this genetic instrument to be used in MR. Both one-sample and two-sample MR analyses suggested that higher genetically predicted adherence to the MD may reduce overall BC risk. Two-sample MR analyses additionally suggested lower risks of ER+ and ER− BC.

### The instrumental variable of adherence to the MD

The instrumental variable, generated by combining all identified genetic variants from the GWAS into a GRS, was strongly associated with the observational MD scores, and reflected adherence to the MD well. This suggests that this genetic instrument is considered less likely to cause weak instrument bias (violation of assumption 1) in an MR analysis. When testing the strength of the association between the genetic variants and exposure, strong associations were found between the genetic instrument and the standardised MD score derived from the FFQ (F =334, R^2^= 0.07%), and 24-hour recall (F = 40.6, R^2^=0.01%). In the MR-PheWAS, the associations of food intake phenotypes passing the multiple testing threshold were consistent with the construction of the modified rMED used for generating MD scores (19). All identified beneficial components of the MD (fruits, vegetables and fish intake) were positively associated with the IV, while less beneficial components (meat and dairy products) were inversely associated with the IV.

More importantly, although food preferences were not used as components of the observational MD score, a substantial number (48 out of 200) of phenotypes in this category were found to be strongly associated with the IV. Among these phenotypes, not only the key components used for generating the MD score were identified, but also additional features of the MD were reflected. For example, based on the illustration of the MD guidelines (MD pyramid) (1), sugary and unhealthy foods that are rich in fat are recommended to be consumed occasionally and in small amounts, and potatoes (preferably fresh) are recommended to be consumed in three or fewer servings weekly. Consistently, the MR-PheWAS analysis showed that the IV was inversely associated with the level of preference for the phenotypes of sugary/fats-rich foods and potatoes, such as non-diet fizzy drinks, and chips/French fries.

Furthermore, the IV was found to be inversely associated with beer and cider intake and liking for bitter/ale, despite moderate alcohol consumption being scored as a beneficial component when deriving the observational MD score from the FFQ (all types of alcohol intake were included in the rMED calculation). According to MD assessment tools, such as the PREDIMED (14-item) score (52) and the MD pyramid (1), wine was the primary recommended type of alcoholic drink to be moderately consumed and always with meals. The results relating to alcohol intake may, to some extent, reflect the preference for reduction in consumption of specific alcohol types. Similarly, cereals were assessed as a beneficial food component in the rMED (19) and whole grains were preferable based on the MD pyramid (1). Although preference for pasta was found to be negatively associated with the IV, the preference for white rice and white bread also showed strong negative associations. This may indicate that the reduced preferences were for certain types of cereal products, which was not contradictory to the MD construction.

Notably, MR requires gene-environment equivalence assumptions (11). When applying this genetic instrument in MR, it assumes that the effect of genetic predisposition to higher MD adherence on BC risk is equivalent to the effect of improving MD adherence by intervention. However, adherence to the MD is a complex behavioural exposure, therefore this assumption may not perfectly hold. For example, dietary interventions may occur later in adulthood and over a relatively short period via dietary behaviour change, whereas genetic predisposition may influence dietary behaviour from early life and exert lifelong effects, potentially acting through biological pathways. Nevertheless, it is reasonable to assume approximate gene–environment equivalence in this context, as both genetic predisposition and dietary interventions may influence BC risk outcomes through overlapping biological pathways, such as regulation of inflammation. Improved biological understanding of the identified genetic variants may further clarify the validity of this assumption in future research.

### Consideration of confounding for causal inference

One of the aims of conducting the PheWAS and MR-PheWAS studies was to test the suitability of using the detected genetic instrument of MD adherence in a future MR study, in order to improve causal inferences. As expected, the comparison between the PheWAS and MR-PheWAS illustrated using the genetic instrument of adherence to the MD was more robust to confounding than the observational analysis. Specifically, the observational MD score was associated with a wide range of phenotypes (PheWAS), many of which could act as confounders between the observational MD score and outcome, if they are also associated with BC risk. In contrast, when using the IV for adherence to the MD, the number of associated phenotypes was substantially reduced, the size of the associations attenuated, and these phenotypes (e.g. BMI) were unlikely to influence the distribution of the genetic instrument.

However, concerns regarding the suitability of the IV for adherence to the MD arise from phenotypes that may act as markers of wider population structure, such as socioeconomic status and education level. The MD is considered a healthy dietary pattern and is more likely to be observed in populations of higher socioeconomic position and educational attainment, as reflected in the PheWAS results. If such phenotypes, which may reflect underlying population structure, were associated with the genetic instrument and with outcomes tested in the subsequent MR (e.g. BC risk), and if this structure was not fully accounted for, this could result in confounding of the association between the genetic instrument and outcomes and thus violate MR assumption 2. Therefore, MR-PheWAS was performed to see if there are phenotypes that may indicate population structure, and to identify potential pleiotropic pathways. By further checking phenotypes considered as potential confounders of the association between adherence to the MD and BC risk that may reflect population structure, the strong associations between the observational MD score with ethnicity, education (qualifications), and deprivation (Townsend deprivation index) no longer passed the Bonferroni threshold when the genetic instrument was used as the exposure in the MR-PheWAS. This suggests that there is limited evidence that known phenotypes, potentially acting as markers of population structure, will confound the association between the genetic instrument and the outcome in MR, and therefore there is less concern regarding violation of MR assumption 2. While the effects of these potential confounding factors have been tested for in the MR-PheWAS analyses, there may still be other variables that could lead to MR assumption 2 violations, as is the case for all MR analyses. In addition, any associations between phenotypes identified in the MR-PheWAS are much more likely to reflect violations of MR assumption 3.

### Consideration of horizontal pleiotropy

Apart from the diet-related phenotypes that reflect adherence to the MD in the MR-PheWAS, there were still a variety of phenotypes associated with both the observational MD score and the genetic instrument (e.g. apolipoprotein B and time spending watching television), or associated with the genetic instrument only (e.g. platelet distribution width). It is possible that some of those associations were observed due to chance, or may not have a direct effect on the outcome that violate assumption 3 in a MR analysis (i.e. the phenotype only associated with the genetic instrument, not associated with the tested outcome in MR analysis). However, when using the IV of adherence to the MD to investigate associations with outcomes, the phenotypes (e.g. apolipoprotein B) that associated with the IV are likely to be either on the causal pathway that acts through the exposure of interest, or on a different direct pathway resulting in horizontal pleiotropy. Considering the IVW and MR Egger results for BC risk and subtypes of BC were directionally different, the bias due to horizontal pleiotropy and violation of MR assumption 3 could not be ruled out. The pleiotropic association of SNPs could be addressed by using multivariable MR in the future, which uses SNPs associated with multiple factors to simultaneously assess the causal relationship between each factor and the outcomes (53).

## Strengths and limitations

To the best of the authors’ knowledge, this study is the first GWAS to identify genetic variants associated with adherence to the MD, investigated its suitability to be used as the genetic instrument in MR, and demonstrated its application in MR to explore the effect of adherence to the MD on BC risk. The GWAS applied relatively stringent thresholds to identify genetic variants and employed the genomic control method for the GWAS quality control. The strength of the association between the identified genetic instrument and adherence to the MD was validated by using a different observational MD score (24-hour recall), demonstrating that it is a potentially suitable instrument to be used in future causal inference testing. In addition, the suitability of the identified genetic instrument was tested by an observational PheWAS and a MR-PheWAS, which provided important insights for this genetic instrument’s further applications in MR analysis. Additionally, this study investigated the effect of the MD pattern, rather than a single food item or nutrient, which supports direct application in clinical practice and translation into public health guidelines.

This study also has several limitations. Firstly, the GWAS analysis was conducted using PLINKv2.00, which requires homogeneous populations (54). To restrict individuals of European ancestry in the UKB, exclusions were applied, which reduced the sample size and generalisability of results. Although the first ten principal components were adjusted for in the analysis, and genomic control was performed to reduce the GWAS inflation, the Q-Q plot still indicated potential inflation, which may reflect population stratification in GWAS results (29). As a result, the IV could be overestimated due to more ‘significant’ SNPs being included and MR assumption 2 might be violated due to confounding introduced between the genetic instrument and outcome in the analysis. Future studies could consider using the BOLT-LMM method to allow a larger range of participants to be included and address population structure and relatedness by linear mixed models (55, 56), and also using LD score regression to quantify and account for potential population stratification (57). In addition, due to the limitations of PHESANT, the observed associations with phenotypes are not independent, which should not be interpreted in isolation (15), such as the observed positive associations between the genetic instrument of MD adherence and apolipoprotein B, and cholesterol-lowering medication. Such associations need to be interpreted cautiously and further investigated according to PHESANT variable coding rules and specific research questions. Furthermore, due to data availability, the MR-PheWAS analyses were conducted in the same UKB sample that was used to perform the GWAS for identifying the genetic instruments. This overlap may introduce bias due to the winner’s curse, whereby genetic associations with MD adherence are overestimated in the discovery sample. Consequently, associations identified in the MR-PheWAS may be exaggerated, potentially leading to inflated effect estimates in subsequent MR analyses. The most common way to address this limitation is using an unweighted GRS instead of a weighted score derived from the GWAS effect estimates in the same dataset, which was subsequently applied in one-sample MR sensitivity analysis in this study.

Moreover, due to limitations of dietary assessment methods, including over- or under-reporting and misclassification (58), and because the FFQ used in UKB only included broad and generic food categories, observational adherence to the MD (MD score) derived from the FFQ and used in the GWAS may have been assessed inaccurately. Consequently, although the genetic variants are measured with high precision, the MR effect estimates of the association between MD adherence and outcomes may still be prone to measurement error when using this genetic instrument identified in the GWAS. In addition, adjusting for BMI as in one-sample MR was used in sensitivity analyses, due to its strong association with GRS of adherence to the MD, and it is a potential confounder between the observational MD score and BC risk. However, the conditioning on BMI might induce collider bias in MR by inducing a non-causal pathway between the GRS and other factors that cause BMI and BC risk. Furthermore, the findings of this study may not be directly generalisable to other populations, as all analyses were conducted in participants classified as EUR-like or were further restricted to the White British population. Apart from potential genetic differences, such as variation in allele frequencies and LD, the association between MD adherence and BC risk may depend on the population’s diet, because adopting a more Mediterranean dietary pattern may replace different foods in different settings. Therefore, the effect may differ in populations with substantially different habitual diets. Replication in populations with diverse dietary patterns and genetic ancestries is therefore needed. Lastly, the biological functions of the SNPs included in this study were not explored. This may limit our ability to identify potential horizontal pleiotropic pathways that could violate MR assumption 3 and should therefore be considered when interpreting the MR findings.

## Conclusion

This study identified 16 genetic variants that showed strong associations with adherence to the MD, and demonstrated the potential suitability of using these genetic variants in MR. Although the MR analysis suggested a potential protective effect of the MD on BC risk, future research is needed to improve the genetic instrument for adherence to the MD and address potential bias in current causal inference analyses in order to obtain more robust evidence.

## Data Availability

Individual-level data described in the manuscript are available under restricted access through UK Biobank’s data access procedures. Individual-level data used in this study are available through UK Biobank subject to approved access procedures (https://www.ukbiobank.ac.uk/). Breast cancer GWAS summary statistics from the Breast Cancer Association Consortium (BCAC) are available through the consortium's data access arrangements. A codebook for exposure, outcome and covariate variables will be made available upon reasonable request.

## Acknowledgements

GC designed and conducted the study, analysed data and wrote the paper. TD, SL and AP advised on study design, TD, SL, AP and HG supported data analysis, data interpretation and manuscript preparation. GC had primary responsibility for final content. All authors read and approved the final manuscript. This research has been conducted using the UK Biobank Resource under Application Number 40644. This research was supported by the NIHR Biomedical Research Centre at the University Hospitals Bristol NHS Foundation Trust and the University of Bristol. The views expressed in this publication are those of the authors and not necessarily those of the NHS, the National Institute for Health Research or the Department of Health and Social Care.

## Data Availability

Data described in the manuscript are available under restricted access through UK biobank’s data access procedures. Code book for exposure, outcome and covariate variables will be made available upon request. Analytic code will not be made available because this study only utilised publicly available software tools for observational and genetic analyses, which are cited throughout the manuscript and reporting summary.

## Declaration of Generative AI and AI-assisted technologies in the writing process

During the preparation of this work, the authors used ChatGPT (OpenAI, GPT-5.5) to assist with language editing, improving clarity and readability. After using this tool, the authors reviewed and edited the content as needed and take full responsibility for the content of the publication.

## Abbreviations

BC: breast cancer
BCAC: Breast Cancer Association Consortium
BMI: body mass index
BMD: bone mineral density
CI: confidence interval
DNA: deoxyribonucleic acid
ER: oestrogen receptor (ER+, oestrogen receptor-positive; ER−, oestrogen receptor-negative)
EUR-like: European-like; genetically defined ancestry subset
FFQ: food frequency questionnaire
GC: genomic control
GRS: genetic risk score
GWAS: genome-wide association study
HRC: Haplotype Reference Consortium
HRT: hormone-replacement therapy
ICD: International Classification of Diseases
IV: instrumental variable
IVW: inverse-variance weighted
LD: linkage disequilibrium
LDL: low-density lipoprotein
MAF: minor allele frequency
MD: Mediterranean diet
MET: metabolic equivalent
MR: Mendelian randomization
MR-PheWAS: Mendelian randomization phenome-wide association study
OR: odds ratio
PC: principal component
PCA: principal components analysis
PheWAS: phenome-wide association study
PHESANT: phenome-scan analysis tool used for automated analysis of UK Biobank phenotypes
PREDIMED: Prevención con Dieta Mediterránea
Q-Q: quantile-quantile
RCT: randomised controlled trial
rMED: relative Mediterranean diet score
RR: risk ratio
SE: standard error
SNP: single nucleotide polymorphism
TSLS: two-stage least squares
UK BiLEVE: UK Biobank Lung Exome Variant Evaluation
UKB: UK Biobank

## References

1. Bach-Faig A, Berry EM, Lairon D, Reguant J, Trichopoulou A, Dernini S, et al. Mediterranean diet pyramid today. Science and cultural updates. Public health nutrition. 2011;14(12A):2274–84.

2. Hidalgo-Mora JJ, García-Vigara A, Sánchez-Sánchez ML, García-Pérez M, Tarín J, Cano A. The Mediterranean diet: A historical perspective on food for health. Maturitas. 2020;132:65–9.

3. Willett WC, Sacks F, Trichopoulou A, Drescher G, Ferro-Luzzi A, Helsing E, et al. Mediterranean diet pyramid: a cultural model for healthy eating. The American Journal of Clinical Nutrition. 1995;61(6):1402S–6S.

4. Jochems SHJ, Van Osch FHM, Bryan RT, Wesselius A, van Schooten FJ, Cheng KK, et al. Impact of dietary patterns and the main food groups on mortality and recurrence in cancer survivors: a systematic review of current epidemiological literature. BMJ Open. 2018;8(2):e014530.

5. Hu FB. Dietary pattern analysis: a new direction in nutritional epidemiology. Curr Opin Lipidol. 2002;13(1):3–9.

6. González-Palacios Torres C, Barrios-Rodríguez R, Muñoz-Bravo C, Toledo E, Dierssen T, Jiménez-Moleón JJ. Mediterranean diet and risk of breast cancer: An umbrella review. Clin Nutr. 2023;42(4):600–8.

7. Bray F, Laversanne M, Sung H, Ferlay J, Siegel RL, Soerjomataram I, et al. Global cancer statistics 2022: GLOBOCAN estimates of incidence and mortality worldwide for 36 cancers in 185 countries. CA Cancer J Clin. 2024;74(3):229–63.

8. Morze J, Danielewicz A, Przybylowicz K, Zeng HM, Hoffmann G, Schwingshackl L. An updated systematic review and meta-analysis on adherence to mediterranean diet and risk of cancer. European Journal of Nutrition. 2021;60(3):1561–86.

9. Lawlor DA, Harbord RM, Sterne JAC, Timpson N, Davey Smith G. Mendelian randomization: Using genes as instruments for making causal inferences in epidemiology. Statistics in Medicine. 2008;27(8):1133–63.

10. Haycock PC, Burgess S, Wade KH, Bowden J, Relton C, Davey Smith G. Best (but oft-forgotten) practices: the design, analysis, and interpretation of Mendelian randomization studies. Am J Clin Nutr. 2016;103(4):965–78.

11. Sanderson E, Glymour MM, Holmes MV, Kang H, Morrison J, Munafò MR, et al. Mendelian randomization. Nature Reviews Methods Primers. 2022;2(1):6.

12. Glymour MM, Tchetgen Tchetgen EJ, Robins JM. Credible Mendelian randomization studies: approaches for evaluating the instrumental variable assumptions. Am J Epidemiol. 2012;175(4):332–9.

13. Keele L, Zhao Q, Kelz RR, Small D. Falsification Tests for Instrumental Variable Designs With an Application to Tendency to Operate. Med Care. 2019;57(2):167–71.

14. Bastarache L, Denny JC, Roden DM. Phenome-Wide Association Studies. Jama. 2022;327(1):75–6.

15. Millard LAC, Davies NM, Gaunt TR, Davey Smith G, Tilling K. Software Application Profile: PHESANT: a tool for performing automated phenome scans in UK Biobank. Int J Epidemiol. 2018;47(1):29–35.

16. UKbiobank. UK Biobank touch-screen questionnaire: final version 2024 [Available from: https://biobank.ndph.ox.ac.uk/showcase/ukb/docs/TouchscreenQuestionsMainFinal.pdf.

17. Bycroft C, Freeman C, Petkova D, Band G, Elliott LT, Sharp K, et al. The UK Biobank resource with deep phenotyping and genomic data. Nature. 2018;562(7726):203–9.

18. Willett WC, Howe GR, Kushi LH. Adjustment for total energy intake in epidemiologic studies. Am J Clin Nutr. 1997;65(4 Suppl):1220S–8S; discussion 9S–31S.

19. Buckland G, González CA, Agudo A, Vilardell M, Berenguer A, Amiano P, et al. Adherence to the Mediterranean Diet and Risk of Coronary Heart Disease in the Spanish EPIC Cohort Study. American Journal of Epidemiology. 2009;170(12):1518–29.

20. StataCorp. Stata Statistical Software: Release 18. College Station, TX: StataCorp LLC. 2023.

21. O’Connell J, Sharp K, Shrine N, Wain L, Hall I, Tobin M, et al. Haplotype estimation for biobank-scale data sets. Nature Genetics. 2016;48(7):817–20.

22. Ruth Mitchell GH, Tom Dudding, Laura Corbin, Sean Harrison, Lavinia Paternoster. UK Biobank Genetic Data: MRC-IEU Quality Control, version 2. 2019.

23. Huang J, Howie B, McCarthy S, Memari Y, Walter K, Min JL, et al. Improved imputation of low-frequency and rare variants using the UK10K haplotype reference panel. Nature Communications. 2015;6(1):8111.

24. McCarthy S, Das S, Kretzschmar W, Delaneau O, Wood AR, Teumer A, et al. A reference panel of 64,976 haplotypes for genotype imputation. Nat Genet. 2016;48(10):1279–83.

25. Howie B, Marchini J, Stephens M. Genotype Imputation with Thousands of Genomes. G3 Genes|Genomes|Genetics. 2011;1(6):457–70.

26. Galinsky Kevin J, Bhatia G, Loh P-R, Georgiev S, Mukherjee S, Patterson Nick J, et al. Fast Principal-Component Analysis Reveals Convergent Evolution of ADH1B in Europe and East Asia. The American Journal of Human Genetics. 2016;98(3):456–72.

27. Manichaikul A, Mychaleckyj JC, Rich SS, Daly K, Sale M, Chen WM. Robust relationship inference in genome-wide association studies. Bioinformatics. 2010;26(22):2867–73.

28. Purcell S, Neale B, Todd-Brown K, Thomas L, Ferreira MA, Bender D, et al. PLINK: a tool set for whole-genome association and population-based linkage analyses. Am J Hum Genet. 2007;81(3):559–75.

29. McCarthy MI, Abecasis GR, Cardon LR, Goldstein DB, Little J, Ioannidis JPA, et al. Genome-wide association studies for complex traits: consensus, uncertainty and challenges. Nature Reviews Genetics. 2008;9(5):356–69.

30. Devlin B, Roeder K. Genomic Control for Association Studies. Biometrics. 1999;55(4):997–1004.

31. Castro-Espin C, Bonet C, Crous-Bou M, Nadal-Zaragoza N, Tjønneland A, Mellemkjær L, et al. Association of Mediterranean diet with survival after breast cancer diagnosis in women from nine European countries: results from the EPIC cohort study. BMC Medicine. 2023;21(1):225.

32. Lundqvist A, Andersson E, Ahlberg I, Nilbert M, Gerdtham U. Socioeconomic inequalities in breast cancer incidence and mortality in Europe-a systematic review and meta-analysis. Eur J Public Health. 2016;26(5):804–13.

33. Hoxha I, Sadiku F, Hoxha L, Nasim M, Christine Buteau MA, Grezda K, et al. Breast Cancer and Lifestyle Factors: Umbrella Review. Hematol Oncol Clin North Am. 2024;38(1):137–70.

34. Yiallourou A, Pantavou K, Markozannes G, Pilavas A, Georgiou A, Hadjikou A, et al. Non-genetic factors and breast cancer: an umbrella review of meta-analyses. BMC Cancer. 2024;24(1):903.

35. Chan DSM, Abar L, Cariolou M, Nanu N, Greenwood DC, Bandera EV, et al. World Cancer Research Fund International: Continuous Update Project-systematic literature review and meta-analysis of observational cohort studies on physical activity, sedentary behavior, adiposity, and weight change and breast cancer risk. Cancer Causes Control. 2019;30(11):1183–200.

36. Cancer CGoHFiB. Menarche, menopause, and breast cancer risk: individual participant meta-analysis, including 118 964 women with breast cancer from 117 epidemiological studies. Lancet Oncol. 2012;13(11):1141–51.

37. Cancer CGoHFiB. Type and timing of menopausal hormone therapy and breast cancer risk: individual participant meta-analysis of the worldwide epidemiological evidence. The Lancet. 2019;394(10204):1159–68.

38. Gierisch JM, Coeytaux RR, Urrutia RP, Havrilesky LJ, Moorman PG, Lowery WJ, et al. Oral contraceptive use and risk of breast, cervical, colorectal, and endometrial cancers: a systematic review. Cancer Epidemiol Biomarkers Prev. 2013;22(11):1931–43.

39. BCAC. Breast Cancer Association Consortium (BCAC) Centre For Cancer Genetic Epidemiology: University of Cambridge; 2025 [Available from: https://www.ccge.medschl.cam.ac.uk/breast-cancer-association-consortium-bcac.

40. Michailidou K, Lindström S, Dennis J, Beesley J, Hui S, Kar S, et al. Association analysis identifies 65 new breast cancer risk loci. Nature. 2017;551(7678):92–4.

41. Morra A, Escala-Garcia M, Beesley J, Keeman R, Canisius S, Ahearn TU, et al. Association of germline genetic variants with breast cancer-specific survival in patient subgroups defined by clinic-pathological variables related to tumor biology and type of systemic treatment. Breast Cancer Res. 2021;23(1):86.

42. Burgess S, Thompson SG. Bias in causal estimates from Mendelian randomization studies with weak instruments. Statistics in Medicine. 2011;30(11):1312–23.

43. IEU M. Mendelian Randomization Dictionary: MRC Integrative Epidemiology Unit, University of Bristol; 2021 [Available from: https://mr-dictionary.mrcieu.ac.uk/.

44. John Fox CK, Achim Zeileis. ivreg: Two-Stage Least-Squares Regression with Diagnostics 2024 [Available from: https://cran.r-project.org/web/packages/ivreg/vignettes/ivreg.html.

45. Brunner K. The American Economic Review. 1955;45(4):680–2.

46. Hemani G, Zheng J, Elsworth B, Wade KH, Haberland V, Baird D, et al. The MR-Base platform supports systematic causal inference across the human phenome. Elife. 2018;7.

47. Zheng J, Baird D, Borges MC, Bowden J, Hemani G, Haycock P, et al. Recent Developments in Mendelian Randomization Studies. Curr Epidemiol Rep. 2017;4(4):330–45.

48. Bowden J, Del Greco M F, Minelli C, Davey Smith G, Sheehan N, Thompson J. A framework for the investigation of pleiotropy in two-sample summary data Mendelian randomization. Statistics in Medicine. 2017;36(11):1783–802.

49. Bowden J, Davey Smith G, Burgess S. Mendelian randomization with invalid instruments: effect estimation and bias detection through Egger regression. International Journal of Epidemiology. 2015;44(2):512–25.

50. Bowden J, Davey Smith G, Haycock PC, Burgess S. Consistent Estimation in Mendelian Randomization with Some Invalid Instruments Using a Weighted Median Estimator. Genetic Epidemiology. 2016;40(4):304–14.

51. Hartwig FP, Davey Smith G, Bowden J. Robust inference in summary data Mendelian randomization via the zero modal pleiotropy assumption. International Journal of Epidemiology. 2017;46(6):1985–98.

52. Martínez-González MA, García-Arellano A, Toledo E, Salas-Salvadó J, Buil-Cosiales P, Corella D, et al. A 14-item Mediterranean diet assessment tool and obesity indexes among high-risk subjects: the PREDIMED trial. PLoS One. 2012;7(8):e43134.

53. Burgess S, Thompson SG. Multivariable Mendelian Randomization: The Use of Pleiotropic Genetic Variants to Estimate Causal Effects. American Journal of Epidemiology. 2015;181(4):251–60.

54. Marees AT, de Kluiver H, Stringer S, Vorspan F, Curis E, Marie-Claire C, et al. A tutorial on conducting genome-wide association studies: Quality control and statistical analysis. Int J Methods Psychiatr Res. 2018;27(2):e1608.

55. Loh P-R, Kichaev G, Gazal S, Schoech AP, Price AL. Mixed-model association for biobank-scale datasets. Nature Genetics. 2018;50(7):906–8.

56. Loh P-R, Tucker G, Bulik-Sullivan BK, Vilhjálmsson BJ, Finucane HK, Salem RM, et al. Efficient Bayesian mixed-model analysis increases association power in large cohorts. Nature Genetics. 2015;47(3):284–90.

57. Bulik-Sullivan BK, Loh PR, Finucane HK, Ripke S, Yang J, Patterson N, et al. LD Score regression distinguishes confounding from polygenicity in genome-wide association studies. Nat Genet. 2015;47(3):291–5.

58. Shim JS, Oh K, Kim HC. Dietary assessment methods in epidemiologic studies. Epidemiol Health. 2014;36:e2014009.

