## Supplementary Materials and Tables for "Adherence to the Mediterranean diet and risk of breast cancer: a genome-wide association and Mendelian randomization study"

**Supplementary material 1 Method for derivation of the MD score**

The rMED score, referred to as the MD score, was derived within the whole UK Biobank (UKB) dataset for all UKB participants.

**Step 1:** Food intake data from both types of dietary assessments (FFQ and 24-hour recall) were transformed into grams per day and total energy intake calculated. Data from the FFQ were transformed into grams per day by using standard portion size estimations informed by the British Dietetic Association (1) and energy intake was calculated based on The Composition of Foods Integrated Dataset 2021 (2). Data from the 24-hour recall were transformed into grams per day by using standard portion size estimations from “Food portion sizes” (3), which was used to present the unit of individual food (e.g. a medium tomato) listed in the 24-hour recall questionnaire. The total energy intakes based on the 24-hour recall for each time point already existed as variables in UKB (Data -Field 26002). The responses ‘Do not know’ or ‘Prefer not to answer’ for a food item were replaced by the median intake of UKB consumers of this food item. The responses of portion size ‘less than one’ were coded as 0.5 portion for transformation into grams per day. When the quantity of portions was unavailable for a specific food item contributing to the MD score (i.e. food consumption was only recorded as Yes/No), one portion was assumed if participants had recorded ‘yes’ and zero portion if they had recorded ‘no’. Missing data due to the question not being answered by the participant were coded as 0 to represent no.

**Step 2**: Following step 1, dietary intake data were grouped into the components of the rMED and total food intake was calculated for each component. Contributing foods from the FFQ and 24 hour recalls for each component of the rMED were informed by the classification used by published studies investigating MD and health outcomes using UKB data (4, 5). Details of specific foods included in each component can be found in Supplementary Table 1.

**Step 3**: Total energy intake as a confounder of food intake and health outcomes was adjusted for by using the nutrient density model method (6). This involved calculating the total daily intake for each food component of the rMED for each participant, and dividing this by their total energy intake, as in Buckland et al (2009)(7) (alcohol was excluded as it was not considered an essential source of energy intake). This estimate was calculated as a ratio to express intake as energy density (6). Using this ratio to adjust for energy intake has the advantage of using the individual ratio of energy density for adjustment rather than statistical models, such as residual models (6). Thus, the total energy intake of non-consumers of a food item could be adjusted for individually, without the potential risk of affecting or violating the assumptions of statistical models.

**Step 4**: To calculate the MD score and assess the level of adherence to the MD for each participant in UKB, the estimate of energy density (calculated in step 3) was used to allocate a score to each component of the rMED (Supplementary Table 2)

For fruit (including nuts), vegetables, legumes, cereals and cereal products, and fish and seafood (foods that are considered beneficial in the MD), the ratios calculated in step 3 were divided into tertiles. A score of 0, 1, 2 was assigned to the first, second and third tertiles, respectively. Due to the large number of non-consumers of fish/seafood and legumes in the 24-hour recall data, tertiles could not be applied. Instead, 0 points were assigned to non-consumers, 1 point was assigned when intake was below the median, and 2 points were assigned when intake was at or above median of consumers, respectively. The ratio of monounsaturated fatty acids (MUFA) / saturated fatty acids (SFA) (i.e. existing variables in the UKB dataset) was assigned a score of 0 for intakes below the median, and 1 for intakes equal to or above the median (8) for the 24-h recall data. For meat and meat products, and dairy products (foods that were considered less beneficial in the MD), the ratios calculated in step 3 were assigned a reverse score of 2, 1, 0 to the first, second and third tertiles, respectively.

In the traditional MD, alcohol was considered beneficial if consumed in moderate amounts (9, 10). In this secondary data analysis, the alcohol consumption generated from FFQ data was assigned a score of 2 if intake was below the median, and 0 for non-consumers or if intake was above the median (7). Alcohol consumption from the 24-hour recall was an existing variable in the UKB dataset (Data Field 26030). Moderate consumption in the range of 5–25 g/day (7, 10) was assigned a score of 2, and 0 was assigned for alcohol intakes >25 g/ day or <5 g/day.

If an eligible participant had more than one set of FFQ assessment, the data recorded at the first time point after BC diagnosis were selected to derive the MD score. The dietary data from the FFQ were used in the main analysis in order to reduce the risk of selection bias, as nearly all participants had their diet assessed using this method. The derived MD scores were averaged across the time points (range: 1-5 occasions), for which participants completed this questionnaire to represent habitual diet as closely as possible (5)

Supplementary Table 1 Contribution foods and field IDs of each food intake variable

| **Food component** | **Contributing foods from the FFQ** | **Contributing foods from the 24-hour recall** |
| --- | --- | --- |
| **Fruits** | Dried fruit (1319), Fresh fruit (1309) | Apple (104450), pear (104560), orange (104530), satsuma (104540), grapefruit (104490), banana (104460), grape (104500), melon (104520), peach/ nectarine (104550), plum (104580), berry (104470), dried fruit (104430), stewed fruit (104410), mixed fruit (104440), prune (104420), cherry (104480), mango (104510), pineapple (104570), other fruit (104590), Unsalted nuts (102440), salted nuts (102430), unsalted peanuts (102420), salted peanuts (102410), peanut butter (20088), fruit smoothie (100220), grapefruit juice (100200), orange juice (100190), pure fruit/vegetable juice (100210), seeds (102450) |
| **Vegetables** | Cooked vegetable (1289), Salad / raw vegetable (1299), | Carrot (104170), spinach (104300), broccoli (104140), cabbage/ kale (104160), sprouts (104310), courgette (104200), cauliflower (104180), parsnip (104270), turnip/ swede (104360), leek (104230), onion (104260), garlic (104220), mushroom (104250), sweet pepper (104290), side salad (104090), lettuce (104240), cucumber (104210), celery (104190), watercress (104370), fresh tomato (104340), tin tomato (104350), sweetcorn (104320), beetroot (104130), avocado (104100), mixed vegetables (104060), vegetable pieces (104070), butternut squash (104150), other veg (104380), olives (102490), coleslaw (104080), vegetables from canned soup (102540), vegetables from homemade soup (102620), green bean (104120), peas (104280), sweet potato (104330) |
| **Legumes** | NA | broad beans (104110), baked beans (104000), pulses (104010), tofu (103270), hummus (20088-336), pulses from canned soup (102540), pulses from homemade soup (102620) |
| **Cereals** | Bread (1438), cereal (1458) | sliced bread (100950), bread roll (101160), baguette (101020), bap (101090), other bread (101270), crisp bread (101250), porridge (100770), muesli (100800), oat crunch (100810), sweetened cereal (100820), plain cereal (100830), bran cereal (100840), whole wheat cereal (100850), other cereal (100860), white rice (102730), brown rice (102740), white pasta (102710), wholemeal pasta (102720), couscous (102770), cereal bar (102370), other grain (102780), Garlic bread (101240), Naan bread (101230), oatcakes (101260), Snackpot (102760), Sushi (102750), can pasta soup (102540), home pasta soup (102620), boiled/ baked potato (104030), mashed potato (104050), fried potato (104020) |
| **Fish and seafood** | Non-oily fish (1339), Oily fish (1329) | Battered fish (103180), breaded fish (103170), white fish (103190), oily fish (103160), shellfish (103220), other fish (103230), tinned tuna (103150), prawn (103200), lobster/ crab (103210), fish from canned soup (102540), fish from homemade soup (102620) |
| **Lipid ratio** | NA | Monounsaturated fatty acids (26032), saturated fatty acids 26014 |
| **Meat** | Processed meat (1349), Poultry (1359), Beef (1369), Lamb/mutton (1379), Pork (1389) | Beef (103020), pork (103030), lamb (103040), red meat from canned soup (102540, 20108), red meat from homemade soup (102620, 20109), Bacon (103070), ham (103080), sausage (103010), liver (103090), meat from Scotch egg (103090), Poultry (103060), breaded poultry (103050), white meat from canned soup (102540, 20108), white meat from homemade soup (102620), (20109) Whole egg (102940), omelette (102950), egg sandwiches (102960), scotch egg (102970), other egg (102980), other meat intake (103100) |
| **Dairy product** | Cheese (1408) | Yogurt (102090), low fat hard cheese (102810), hard cheese (102820), low fat cheese spread (102850), cheese spread (102860), soft cheese (102830), goat cheese (102900), blue cheese (102840), feta (102880), mozzarella (102890), other cheese (102910), cottage cheese (102870), milk (100520), flavoured milk (100530), added milk instant coffee (100260, 100250), added milk filtered coffee (100280, 100270), added milk espresso (100320, 100310), added milk other coffee (100350, 100330), added milk standard tea (100460, 100400), added milk rooibos tea (100480, 100410), dairy smoothie (100230), latte (100300), cappuccino (100290), milk added to cereal (100890), types of spreads/sauces consumed (20088-333 cream, 20088-347 cheese sauce) |
| **Alcohol** | Red wine (1568), champagne (1578), beer plus cider (1588), fortified wine (1608), other alcoholic drink (5364) | Alcohol (26030) |

Supplementary Table 2 Construction of the modified rMED

|  |  | MD score values | | |  |  |
| --- | --- | --- | --- | --- | --- | --- |
|  |  | **0** | **1** | **2** | **Maximum**  **(FFQ)** | **Maximum**  **(24-h recall)** |
| 1 | Fruit | Tertile 1 | Tertile 2 | Tertile 3 | 2 | 2 |
| 2 | Vegetable | Tertile 1 | Tertile 2 | Tertile 3 | 2 | 2 |
| 3 | Legume | Non-consumer* | < median* (consumer) | >=median* (consumer) | Data not available | 2 |
| 4 | Cereal | Tertile 1 | Tertile 2 | Tertile 3 | 2 | 2 |
| 5 | Fish and seafood | Tertile 1 | Tertile 2 or  < median* (consumer) | Tertile 3 or  >=median* (consumer) | 2 | 2 |
| 6 | MUFA/SFA Lipid ratio | <median* | >= median* | N/A* | Data not available | 1 |
| 7 | Meat and meat product | Tertile 3 | Tertile 2 | Tertile 1 | 2 | 2 |
| 8 | Dairy product | Tertile 3 | Tertile 2 | Tertile 1 | 2 | 2 |
| 9 | Alcohol | >= Median /Non-consumer or  < Moderate /  > Moderate  (5–25 g/day) | NA | Consumer & < Median) or  Moderate  (5–25 g/day) | 2 | 2 |
| Total |  |  |  |  | 14 | 17 |

rMED: relative MD score; FFQ: food frequency questionnaire; g: grams; MD: Mediterranean diet MUFA: monounsaturated fatty acids; SFA: saturated fatty acids; NA: not applicable

*For 24 hour recall data only

1.	BDA. Portion sizes: British Dietetic Association; 2021 [Available from: <https://www.bda.uk.com/resource/food-facts-portion-sizes.html>.

2.	GOV.UK. Composition of foods integrated dataset Public Health England2021 [Available from: <https://www.gov.uk/government/publications/composition-of-foods-integrated-dataset-cofid>.

3.	Ministry of Agriculture FaF. Food portion sizes: HMSO; 1993.

4.	Livingstone KM, Abbott G, Bowe SJ, Ward J, Milte C, McNaughton SA. Diet quality indices, genetic risk and risk of cardiovascular disease and mortality: a longitudinal analysis of 77 004 UK Biobank participants. BMJ Open. 2021;11(4):e045362.

5.	Shannon OM, Ranson JM, Gregory S, Macpherson H, Milte C, Lentjes M, et al. Mediterranean diet adherence is associated with lower dementia risk, independent of genetic predisposition: findings from the UK Biobank prospective cohort study. BMC Med. 2023;21(1):81.

6.	Willett WC, Howe GR, Kushi LH. Adjustment for total energy intake in epidemiologic studies. Am J Clin Nutr. 1997;65(4 Suppl):1220S–8S; discussion 9S–31S.

7.	Buckland G, González CA, Agudo A, Vilardell M, Berenguer A, Amiano P, et al. Adherence to the Mediterranean Diet and Risk of Coronary Heart Disease in the Spanish EPIC Cohort Study. American Journal of Epidemiology. 2009;170(12):1518–29.

8.	Buckland G, Taylor CM, Emmett PM, Johnson L, Northstone K. Prospective association between a Mediterranean-style dietary score in childhood and cardiometabolic risk in young adults from the ALSPAC birth cohort. Eur J Nutr. 2022;61(2):737–52.

9.	Trichopoulou A, Kouris-Blazos A, Wahlqvist ML, Gnardellis C, Lagiou P, Polychronopoulos E, et al. Diet and overall survival in elderly people. BMJ. 1995;311(7018):1457.

10.	Trichopoulou A, Costacou T, Bamia C, Trichopoulos D. Adherence to a Mediterranean Diet and Survival in a Greek Population. New England Journal of Medicine. 2003;348(26):2599–608.

11.	NIH. Understanding Cancer Prognosis National Cancer Institude 2024 [Available from: <https://www.cancer.gov/about-cancer/diagnosis-staging/prognosis>.

12.	Ruth Mitchell GH, Tom Dudding, Laura Corbin, Sean Harrison, Lavinia Paternoster. UK Biobank Genetic Data: MRC-IEU Quality Control, version 2. 2019.

**Supplementary material 2:** **Breast cancer survivor inclusion and exclusion criteria**

Breast cancer cases were adult females diagnosed with BC, identified from UK cancer registry data (linked with UKB) by using the international Classification of Disease (ICD) codes, including ICD 10 codes: C50 (Malignant neoplasm of breast) and D05 (Carcinoma in situ of breast), as well as ICD 9 codes: 174 (Malignant neoplasm of female breast) and 2330 (Carcinoma in situ of breast).

For BC survivor cases, participants were excluded from the sample if they did not have dietary data recorded, were male BC cases, and where BC diagnosis and death were recorded on the same day. Furthermore, participants whose diet was assessed more than 5 years after their first BC diagnosis were also excluded from the sample. This decision was made because 5-year survival is commonly used by clinicians to define cancer cure (11), so diet assessed after this time was considered less relevant to BC survivorship related outcomes (e.g. BC survival).

To minimise the bias of exaggerated causal effects due to over-fitting in one-sample MR analysis for BC survivorship outcomes (not reported in this study), the effect estimates for each identified independent SNP were reassessed in a total of 327,713 participants that self-reported to be “White British” (n=409,703), excluding BC survivor cases with genetic data (n= 13,435), individuals identified with sex mismatch and relatedness in the UKB (12).

**Supplementary material 3 Regression of standardised MD scores (FFQ and 24-hour recall) on GRS**

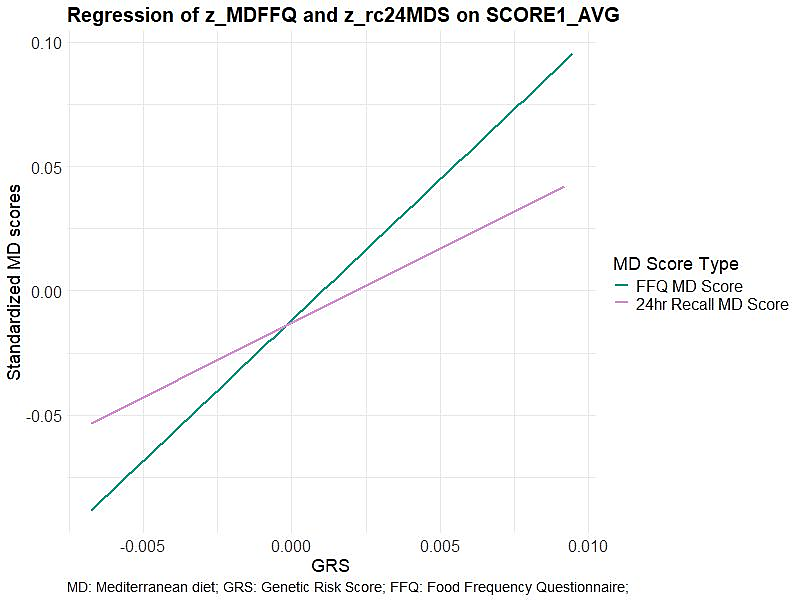

**Supplementary material 4 Top 50 phenotypes associated with observational MD score**

| Variable ID | n | beta | lower | upper | P value* | Test Type | description |
| --- | --- | --- | --- | --- | --- | --- | --- |
| 20600 | 173048 | -0.21114 | -0.21975 | -0.20253 | <1.18E-317 | ORDERED-LOGISTIC | Liking for adding salt to foods |
| 20603 | 173117 | 0.281244 | 0.272398 | 0.290091 | <1.18E-317 | ORDERED-LOGISTIC | Liking for apples |
| 20604 | 169178 | 0.205779 | 0.196911 | 0.214648 | <1.18E-317 | ORDERED-LOGISTIC | Liking for asparagus |
| 20605 | 165386 | 0.233415 | 0.224591 | 0.242239 | <1.18E-317 | ORDERED-LOGISTIC | Liking for aubergine |
| 20606 | 166255 | 0.225243 | 0.216311 | 0.234174 | <1.18E-317 | ORDERED-LOGISTIC | Liking for avocados |
| 20607 | 171825 | -0.44949 | -0.45847 | -0.44052 | <1.18E-317 | ORDERED-LOGISTIC | Liking for bacon |
| 20608 | 171816 | 0.263896 | 0.255085 | 0.272708 | <1.18E-317 | ORDERED-LOGISTIC | Liking for baked/steamed fish |
| 20610 | 171856 | -0.41729 | -0.42618 | -0.40839 | <1.18E-317 | ORDERED-LOGISTIC | Liking for barbequed or grilled meat |
| 20611 | 171919 | -0.4624 | -0.47136 | -0.45345 | <1.18E-317 | ORDERED-LOGISTIC | Liking for beef steak |
| 20612 | 172921 | 0.191085 | 0.182327 | 0.199843 | <1.18E-317 | ORDERED-LOGISTIC | Liking for beetroot |
| 20614 | 161379 | 0.187816 | 0.178886 | 0.196746 | <1.18E-317 | ORDERED-LOGISTIC | Liking for bicycling |
| 20618 | 169618 | 0.241399 | 0.232644 | 0.250153 | <1.18E-317 | ORDERED-LOGISTIC | Liking for black olives |
| 20621 | 171537 | -0.21678 | -0.22555 | -0.208 | <1.18E-317 | ORDERED-LOGISTIC | Liking for bolognese sauce |
| 20622 | 172464 | 0.23911 | 0.230461 | 0.24776 | <1.18E-317 | ORDERED-LOGISTIC | Liking for broad beans |
| 20623 | 173000 | 0.287805 | 0.278853 | 0.296757 | <1.18E-317 | ORDERED-LOGISTIC | Liking for broccoli |
| 20624 | 170205 | 0.269489 | 0.260729 | 0.27825 | <1.18E-317 | ORDERED-LOGISTIC | Liking for brown rice |
| 20626 | 171899 | -0.46831 | -0.47719 | -0.45944 | <1.18E-317 | ORDERED-LOGISTIC | Liking for burgers (meat) |
| 20628 | 172951 | -0.19263 | -0.20139 | -0.18388 | <1.18E-317 | ORDERED-LOGISTIC | Liking for butter on bread |
| 20629 | 161731 | 0.295133 | 0.286137 | 0.304129 | <1.18E-317 | ORDERED-LOGISTIC | Liking for butternut squash |
| 20632 | 173059 | -0.18276 | -0.19133 | -0.1742 | <1.18E-317 | ORDERED-LOGISTIC | Liking for cake icing |
| 20637 | 172962 | 0.201622 | 0.192526 | 0.210718 | <1.18E-317 | ORDERED-LOGISTIC | Liking for cherries |
| 20638 | 172059 | -0.19762 | -0.2068 | -0.18844 | <1.18E-317 | ORDERED-LOGISTIC | Liking for chicken |
| 20640 | 173176 | -0.19392 | -0.20259 | -0.18524 | <1.18E-317 | ORDERED-LOGISTIC | Liking for chips/french fries |
| 20643 | 171696 | -0.208 | -0.21757 | -0.19843 | <1.18E-317 | ORDERED-LOGISTIC | Liking for coffee with sugar |
| 20646 | 172943 | -0.17367 | -0.18225 | -0.16508 | <1.18E-317 | ORDERED-LOGISTIC | Liking for corn flakes |
| 20647 | 173040 | -0.23415 | -0.24277 | -0.22553 | <1.18E-317 | ORDERED-LOGISTIC | Liking for cream |
| 20653 | 170422 | -0.18711 | -0.19605 | -0.17816 | <1.18E-317 | ORDERED-LOGISTIC | Liking for diet fizzy drinks |
| 20654 | 172828 | 0.202082 | 0.193408 | 0.210755 | <1.18E-317 | ORDERED-LOGISTIC | Liking for dried fruit |
| 20656 | 169733 | 0.227903 | 0.219182 | 0.236625 | <1.18E-317 | ORDERED-LOGISTIC | Liking for exercising alone |
| 20658 | 170778 | 0.205951 | 0.19714 | 0.214761 | <1.18E-317 | ORDERED-LOGISTIC | Liking for extra virgin olive oil |
| 20659 | 173075 | -0.32009 | -0.32877 | -0.31141 | <1.18E-317 | ORDERED-LOGISTIC | Liking for fatty foods |
| 20660 | 173010 | 0.231822 | 0.22255 | 0.241093 | <1.18E-317 | ORDERED-LOGISTIC | Liking for fresh tomatoes |
| 20661 | 170569 | -0.38964 | -0.39844 | -0.38084 | <1.18E-317 | ORDERED-LOGISTIC | Liking for fried chicken |
| 20662 | 172394 | -0.21311 | -0.22175 | -0.20446 | <1.18E-317 | ORDERED-LOGISTIC | Liking for fried/battered fish |
| 20663 | 173023 | 0.436881 | 0.42698 | 0.446782 | <1.18E-317 | ORDERED-LOGISTIC | Liking for fruit |
| 20666 | 126360 | 0.200659 | 0.190616 | 0.210701 | <1.18E-317 | ORDERED-LOGISTIC | Liking for globe artichoke |
| 20672 | 170113 | 0.225082 | 0.216346 | 0.233818 | <1.18E-317 | ORDERED-LOGISTIC | Liking for green olives |
| 20674 | 171820 | -0.4318 | -0.44071 | -0.4229 | <1.18E-317 | ORDERED-LOGISTIC | Liking for ham |
| 20676 | 163536 | 0.173169 | 0.164359 | 0.181979 | <1.18E-317 | ORDERED-LOGISTIC | Liking for herring |
| 20681 | 170625 | 0.241875 | 0.23313 | 0.250619 | <1.18E-317 | ORDERED-LOGISTIC | Liking for kiwi fruit |
| 20683 | 171928 | -0.37985 | -0.3888 | -0.3709 | <1.18E-317 | ORDERED-LOGISTIC | Liking for lamb |
| 20685 | 172675 | 0.327549 | 0.318782 | 0.336315 | <1.18E-317 | ORDERED-LOGISTIC | Liking for lentils/beans |
| 20687 | 170057 | 0.235762 | 0.227043 | 0.244482 | <1.18E-317 | ORDERED-LOGISTIC | Liking for mackerel |
| 20691 | 173013 | -0.17147 | -0.18013 | -0.16282 | <1.18E-317 | ORDERED-LOGISTIC | Liking for milk chocolate |
| 20695 | 173060 | 0.227344 | 0.218548 | 0.23614 | <1.18E-317 | ORDERED-LOGISTIC | Liking for oranges |
| 20697 | 173065 | 0.238781 | 0.229975 | 0.247588 | <1.18E-317 | ORDERED-LOGISTIC | Liking for pears |
| 20699 | 172212 | 0.284958 | 0.27625 | 0.293666 | <1.18E-317 | ORDERED-LOGISTIC | Liking for plain yogurt |
| 20700 | 172960 | 0.253232 | 0.24437 | 0.262094 | <1.18E-317 | ORDERED-LOGISTIC | Liking for plums |
| 20702 | 171653 | -0.43032 | -0.43917 | -0.42146 | <1.18E-317 | ORDERED-LOGISTIC | Liking for pork chop |
| 20703 | 172694 | 0.246468 | 0.237636 | 0.255299 | <1.18E-317 | ORDERED-LOGISTIC | Liking for porridge |

MD: Mediterranean diet;* P values shown as “0” in the result were presented as <1.18E-317 , which was the smallest p-value representable for the phenotypes in the results

**Supplementary material 5 Phenotypes associated with GRS of adherence to the MD**

| Variable ID | n | beta | lower | upper | P value | Test Type | description |
| --- | --- | --- | --- | --- | --- | --- | --- |
| 30640 | 438674 | 0.030394 | 0.027439 | 0.033348 | 2.40E-90 | LINEAR | Apolipoprotein B |
| 30110 | 448524 | 0.024531 | 0.021645 | 0.027418 | 2.82E-62 | LINEAR | Platelet distribution width |
| 3144 | 265422 | 0.029599 | 0.025985 | 0.033214 | 6.03E-58 | LINEAR | Heel Broadband ultrasound attenuation, direct entry |
| 1329 | 460061 | 0.041156 | 0.035861 | 0.04645 | 1.96E-52 | ORDERED-LOGISTIC | Oily fish intake |
| 30780 | 440003 | 0.022332 | 0.019392 | 0.025273 | 4.31E-50 | LINEAR | LDL direct |
| 23108 | 454232 | -0.0197 | -0.02233 | -0.01706 | 1.57E-48 | LINEAR | Impedance of leg (left) |
| 78 | 265438 | 0.026685 | 0.023004 | 0.030367 | 8.53E-46 | LINEAR | Heel bone mineral density (BMD) T-score, automated |
| 3147 | 265438 | 0.026685 | 0.023004 | 0.030366 | 8.55E-46 | LINEAR | Heel quantitative ultrasound index (QUI), direct entry |
| 3148 | 265313 | 0.026558 | 0.022878 | 0.030239 | 2.17E-45 | LINEAR | Heel bone mineral density (BMD) |
| 23107 | 454238 | -0.01881 | -0.02142 | -0.01619 | 4.40E-45 | LINEAR | Impedance of leg (right) |
| 23106 | 454215 | -0.01476 | -0.01696 | -0.01256 | 2.20E-39 | LINEAR | Impedance of whole body |
| 1687 | 454343 | 0.036983 | 0.031437 | 0.04253 | 4.88E-39 | ORDERED-LOGISTIC | Comparative body size at age 10 |
| 30650 | 439215 | 0.018887 | 0.016054 | 0.021719 | 5.00E-39 | LINEAR | Aspartate aminotransferase |
| 4120 | 145911 | 0.03101 | 0.026178 | 0.035842 | 2.91E-36 | LINEAR | Heel broadband ultrasound attenuation (right) |
| 3146 | 265438 | 0.023562 | 0.019853 | 0.027271 | 1.44E-35 | LINEAR | Speed of sound through heel |
| 1309 | 446091 | 0.036394 | 0.030544 | 0.042244 | 3.31E-34 | ORDERED-LOGISTIC | Fresh fruit intake |
| 4101 | 145953 | 0.029876 | 0.025031 | 0.034722 | 1.32E-33 | LINEAR | Heel broadband ultrasound attenuation (left) |
| 4123 | 145920 | 0.02962 | 0.024683 | 0.034556 | 6.40E-32 | LINEAR | Heel quantitative ultrasound index (QUI), direct entry (right) |
| 4125 | 145920 | 0.02962 | 0.024683 | 0.034556 | 6.41E-32 | LINEAR | Heel bone mineral density (BMD) T-score, automated (right) |
| 4124 | 145834 | 0.029596 | 0.024661 | 0.034531 | 7.01E-32 | LINEAR | Heel bone mineral density (BMD) (right) |
| 30700 | 440603 | -0.01402 | -0.01639 | -0.01165 | 5.27E-31 | LINEAR | Creatinine |
| 30630 | 401193 | -0.0165 | -0.01933 | -0.01367 | 3.07E-30 | LINEAR | Apolipoprotein A |
| 30610 | 440839 | 0.016737 | 0.013852 | 0.019623 | 6.07E-30 | LINEAR | Alkaline phosphatase |
| 4105 | 145874 | 0.028304 | 0.023359 | 0.03325 | 3.44E-29 | LINEAR | Heel bone mineral density (BMD) (left) |
| 4106 | 145961 | 0.028133 | 0.023186 | 0.03308 | 7.61E-29 | LINEAR | Heel bone mineral density (BMD) T-score, automated (left) |
| 4104 | 145961 | 0.028133 | 0.023186 | 0.033079 | 7.62E-29 | LINEAR | Heel quantitative ultrasound index (QUI), direct entry (left) |
| 30690 | 440824 | 0.016262 | 0.013361 | 0.019163 | 4.45E-28 | LINEAR | Cholesterol |
| 30710 | 439876 | -0.01636 | -0.01928 | -0.01344 | 4.63E-28 | LINEAR | C-reactive protein |
| 1319 | 421419 | 0.033243 | 0.02723 | 0.039255 | 2.30E-27 | ORDERED-LOGISTIC | Dried fruit intake |
| 1448-3 | 255916/446021 | 0 | 0 | 0 | 7.41E-27 | MULTINOMIAL-LOGISTIC | Bread type |
| 4122 | 145920 | 0.02724 | 0.022254 | 0.032226 | 9.58E-27 | LINEAR | Speed of sound through heel (right) |
| 1349 | 461598 | -0.02849 | -0.03374 | -0.02324 | 1.95E-26 | ORDERED-LOGISTIC | Processed meat intake |
| 20736 | 172969 | -0.04457 | -0.05281 | -0.03634 | 2.74E-26 | ORDERED-LOGISTIC | Liking for tomato ketchup |
| 20110#10 | 386861/36530(423391) | 0.058239 | 0.0474 | 0.069077 | 6.15E-26 | LOGISTIC-BINARY | Illnesses of mother: Alzheimer's disease/dementia |
| 20640 | 173176 | -0.04436 | -0.05269 | -0.03604 | 1.52E-25 | ORDERED-LOGISTIC | Liking for chips/french fries |
| 4103 | 145961 | 0.025665 | 0.02067 | 0.03066 | 7.65E-24 | LINEAR | Speed of sound through heel (left) |
| 20704 | 173159 | -0.04257 | -0.05086 | -0.03428 | 8.04E-24 | ORDERED-LOGISTIC | Liking for potato crisps |
| 23104 | 454259 | 0.014689 | 0.011822 | 0.017556 | 1.01E-23 | LINEAR | Body mass index (BMI) |
| 21001 | 460814 | 0.014317 | 0.01147 | 0.017163 | 6.37E-23 | LINEAR | Body mass index (BMI) |
| 23109 | 454201 | -0.01014 | -0.01217 | -0.00811 | 1.11E-22 | LINEAR | Impedance of arm (right) |
| 23110 | 454225 | -0.00981 | -0.01184 | -0.00777 | 3.42E-21 | LINEAR | Impedance of arm (left) |
| 6150#4 | 337347/124150(461497) | 0.031926 | 0.025225 | 0.038627 | 9.84E-21 | LOGISTIC-BINARY | Vascular/heart problems diagnosed by doctor: High blood pressure |
| 20661 | 170569 | -0.03937 | -0.04766 | -0.03107 | 1.32E-20 | ORDERED-LOGISTIC | Liking for fried chicken |
| 1289 | 448283 | 0.025548 | 0.019958 | 0.031138 | 3.29E-19 | ORDERED-LOGISTIC | Cooked vegetable intake |
| 30860 | 403175 | 0.013952 | 0.010887 | 0.017017 | 4.61E-19 | LINEAR | Total protein |
| 6150#100 | 136673/324824(461497) | -0.0298 | -0.03637 | -0.02322 | 6.54E-19 | LOGISTIC-BINARY | Vascular/heart problems diagnosed by doctor |
| 23118 | 454174 | 0.00827 | 0.006422 | 0.010118 | 1.79E-18 | LINEAR | Leg predicted mass (left) |
| 20662 | 172394 | -0.03713 | -0.04543 | -0.02882 | 1.87E-18 | ORDERED-LOGISTIC | Liking for fried/battered fish |
| 1339 | 460498 | 0.024078 | 0.018619 | 0.029536 | 5.31E-18 | ORDERED-LOGISTIC | Non-oily fish intake |
| 23117 | 454180 | 0.008167 | 0.006307 | 0.010028 | 7.60E-18 | LINEAR | Leg fat-free mass (left) |
| 23114 | 454209 | 0.008027 | 0.006188 | 0.009865 | 1.15E-17 | LINEAR | Leg predicted mass (right) |
| 23113 | 454210 | 0.008054 | 0.006204 | 0.009904 | 1.44E-17 | LINEAR | Leg fat-free mass (right) |
| 1408 | 451134 | -0.02307 | -0.02846 | -0.01769 | 4.52E-17 | ORDERED-LOGISTIC | Cheese intake |
| 1180 | 413007 | -0.0234 | -0.02895 | -0.01785 | 1.38E-16 | ORDERED-LOGISTIC | Morning/evening person (chronotype) |
| 1528 | 427227 | 0.023007 | 0.017359 | 0.028655 | 1.41E-15 | ORDERED-LOGISTIC | Water intake |
| 20127 | 374020 | -0.02273 | -0.02833 | -0.01714 | 1.60E-15 | ORDERED-LOGISTIC | Neuroticism score |
| 20741 | 173112 | -0.03358 | -0.04191 | -0.02524 | 2.90E-15 | ORDERED-LOGISTIC | Liking for watching television |
| 30210 | 447732 | 0.011603 | 0.008689 | 0.014517 | 6.02E-15 | LINEAR | Eosinophill percentage |
| 1468-3 | 97656/382286 | 0 | 0 | 0 | 6.66E-15 | MULTINOMIAL-LOGISTIC | Cereal type |
| 23124 | 454059 | 0.011225 | 0.008396 | 0.014055 | 7.58E-15 | LINEAR | Arm fat mass (left) |
| 20659 | 173075 | -0.03255 | -0.04081 | -0.02429 | 1.14E-14 | ORDERED-LOGISTIC | Liking for fatty foods |
| 30620 | 440665 | 0.010929 | 0.008154 | 0.013705 | 1.18E-14 | LINEAR | Alanine aminotransferase |
| 20646 | 172943 | -0.03244 | -0.0407 | -0.02418 | 1.36E-14 | ORDERED-LOGISTIC | Liking for corn flakes |
| 23120 | 454132 | 0.01097 | 0.008141 | 0.013798 | 2.95E-14 | LINEAR | Arm fat mass (right) |
| 1588 | 327390 | -0.02812 | -0.0354 | -0.02084 | 3.09E-14 | ORDERED-LOGISTIC | Average weekly beer plus cider intake |
| 30080 | 448529 | -0.01073 | -0.01354 | -0.00792 | 7.46E-14 | LINEAR | Platelet count |
| 1418-2 | 299591/462020 | 0 | 0 | 0 | 1.06E-13 | MULTINOMIAL-LOGISTIC | Milk type used |
| 20719 | 172091 | -0.03108 | -0.03936 | -0.02279 | 1.95E-13 | ORDERED-LOGISTIC | Liking for sausages (meat) |
| 20687 | 170057 | 0.031269 | 0.022932 | 0.039607 | 1.96E-13 | ORDERED-LOGISTIC | Liking for mackerel |
| 30510 | 449004 | -0.01023 | -0.01296 | -0.00749 | 2.43E-13 | LINEAR | Creatinine (enzymatic) in urine |
| 23105 | 454249 | 0.006983 | 0.005095 | 0.008871 | 4.19E-13 | LINEAR | Basal metabolic rate |
| 20708 | 172108 | -0.03072 | -0.03903 | -0.0224 | 4.44E-13 | ORDERED-LOGISTIC | Liking for red meat |
| 1070 | 437534 | -0.02204 | -0.02786 | -0.01621 | 4.69E-13 | ORDERED-LOGISTIC | Time spent watching television (TV) |
| 1940 | 316916/124886(441802) | -0.02436 | -0.03097 | -0.01775 | 5.18E-13 | LOGISTIC-BINARY | Irritability |
| 3064 | 421399 | -0.00892 | -0.01135 | -0.00649 | 6.31E-13 | LINEAR | Peak expiratory flow (PEF) |
| 30770 | 438447 | 0.010428 | 0.00758 | 0.013276 | 7.11E-13 | LINEAR | IGF-1 |
| 23102 | 454263 | 0.006591 | 0.004784 | 0.008398 | 8.77E-13 | LINEAR | Whole body water mass |
| 1299 | 435065 | 0.021583 | 0.015661 | 0.027504 | 9.04E-13 | ORDERED-LOGISTIC | Salad / raw vegetable intake |
| 23101 | 454225 | 0.006512 | 0.004708 | 0.008316 | 1.49E-12 | LINEAR | Whole body fat-free mass |
| 1428-3 | 241611/461296 | 0 | 0 | 0 | 1.64E-12 | MULTINOMIAL-LOGISTIC | Spread type |
| 6177#100 | 69783/139690(209473) | -0.03486 | -0.04455 | -0.02517 | 1.76E-12 | LOGISTIC-BINARY | Medication for cholesterol, blood pressure or diabetes |
| 23098 | 454268 | 0.009137 | 0.006591 | 0.011682 | 2.00E-12 | LINEAR | Weight |
| 20651 | 172949 | -0.03005 | -0.03845 | -0.02165 | 2.35E-12 | ORDERED-LOGISTIC | Liking for dairy products |
| 21002 | 460984 | 0.009028 | 0.0065 | 0.011556 | 2.58E-12 | LINEAR | Weight |
| 20715 | 172192 | 0.030987 | 0.022306 | 0.039668 | 2.62E-12 | ORDERED-LOGISTIC | Liking for salmon |
| 3143 | 265438 | 0.011664 | 0.008391 | 0.014937 | 2.87E-12 | LINEAR | Ankle spacing width |
| 1960 | 268600/184098(452698) | -0.02129 | -0.0273 | -0.01529 | 3.57E-12 | LOGISTIC-BINARY | Fed-up feelings |
| 20644 | 171732 | 0.029943 | 0.021491 | 0.038396 | 3.81E-12 | ORDERED-LOGISTIC | Liking for coffee without sugar |
| 20623 | 173000 | 0.030113 | 0.021599 | 0.038627 | 4.14E-12 | ORDERED-LOGISTIC | Liking for broccoli |
| 23123 | 454099 | 0.007668 | 0.005497 | 0.009838 | 4.41E-12 | LINEAR | Arm fat percentage (left) |
| 6177#1 | 161052/48421(209473) | 0.037556 | 0.026876 | 0.048237 | 5.50E-12 | LOGISTIC-BINARY | Medication for cholesterol, blood pressure or diabetes: Cholesterol lowering medication |
| 20702 | 171653 | -0.02907 | -0.03736 | -0.02078 | 6.14E-12 | ORDERED-LOGISTIC | Liking for pork chop |
| 20743 | 173096 | -0.02885 | -0.03709 | -0.02062 | 6.54E-12 | ORDERED-LOGISTIC | Liking for white bread |
| 20608 | 171816 | 0.029257 | 0.020842 | 0.037673 | 9.43E-12 | ORDERED-LOGISTIC | Liking for baked/steamed fish |
| 20656 | 169733 | 0.028977 | 0.020637 | 0.037317 | 9.76E-12 | ORDERED-LOGISTIC | Liking for exercising alone |
| 20607 | 171825 | -0.0287 | -0.03705 | -0.02034 | 1.66E-11 | ORDERED-LOGISTIC | Liking for bacon |
| 6160#2 | 335513/125472(460985) | -0.02288 | -0.02956 | -0.01621 | 1.80E-11 | LOGISTIC-BINARY | Leisure/social activities: Pub or social club |
| 20675 | 172925 | -0.029 | -0.03747 | -0.02052 | 1.98E-11 | ORDERED-LOGISTIC | Liking for hard cheese |
| 23119 | 454164 | 0.007449 | 0.005271 | 0.009627 | 2.04E-11 | LINEAR | Arm fat percentage (right) |
| 20003#1140861958 | 409908/52366(462274) | 0.031969 | 0.022558 | 0.041379 | 2.76E-11 | LOGISTIC-BINARY | Treatment/medication code: simvastatin |
| 30530 | 448037 | -0.00947 | -0.01227 | -0.00666 | 3.56E-11 | LINEAR | Sodium in urine |
| 20705 | 173183 | -0.02822 | -0.03664 | -0.0198 | 4.98E-11 | ORDERED-LOGISTIC | Liking for potatoes |
| 2714 | 243733 | -0.02477 | -0.03219 | -0.01736 | 5.85E-11 | ORDERED-LOGISTIC | Age when periods started (menarche) |
| 30810 | 402846 | 0.009793 | 0.006834 | 0.012752 | 8.79E-11 | LINEAR | Phosphate |
| 20621 | 171537 | -0.02764 | -0.036 | -0.01927 | 9.31E-11 | ORDERED-LOGISTIC | Liking for bolognese sauce |
| 1980 | 194799/255592(450391) | -0.01979 | -0.02578 | -0.0138 | 9.38E-11 | LOGISTIC-BINARY | Worrier / anxious feelings |
| 20699 | 172212 | 0.027424 | 0.019114 | 0.035734 | 9.90E-11 | ORDERED-LOGISTIC | Liking for plain yogurt |
| 1950 | 199463/249585(449048) | -0.0198 | -0.02581 | -0.01379 | 1.09E-10 | LOGISTIC-BINARY | Sensitivity / hurt feelings |
| 4080 | 435786 | 0.00905 | 0.0063 | 0.0118 | 1.12E-10 | LINEAR | Systolic blood pressure, automated reading |
| 1508-2 | 202168/362209 | 0 | 0 | 0 | 1.12E-10 | MULTINOMIAL-LOGISTIC | Coffee type |
| 49 | 461465 | 0.009451 | 0.006576 | 0.012325 | 1.16E-10 | LINEAR | Hip circumference |
| 20728 | 171464 | 0.027488 | 0.01911 | 0.035866 | 1.27E-10 | ORDERED-LOGISTIC | Liking for spinach |
| 6153#2 | 206272/43217(249489) | 0.03501 | 0.024239 | 0.04578 | 1.88E-10 | LOGISTIC-BINARY | Medication for cholesterol, blood pressure, diabetes, or take exogenous hormones: Blood pressure medication |
| 23112 | 454221 | 0.007401 | 0.0051 | 0.009703 | 2.90E-10 | LINEAR | Leg fat mass (right) |
| 20626 | 171899 | -0.02652 | -0.03479 | -0.01826 | 3.17E-10 | ORDERED-LOGISTIC | Liking for burgers (meat) |
| 23116 | 454198 | 0.007219 | 0.004943 | 0.009494 | 5.03E-10 | LINEAR | Leg fat mass (left) |
| 30070 | 448530 | 0.009188 | 0.00628 | 0.012097 | 5.93E-10 | LINEAR | Red blood cell (erythrocyte) distribution width |
| 20698 | 172933 | -0.02614 | -0.03442 | -0.01785 | 6.30E-10 | ORDERED-LOGISTIC | Liking for pizza |
| 23126 | 454030 | 0.005717 | 0.003895 | 0.007538 | 7.73E-10 | LINEAR | Arm predicted mass (left) |
| 30090 | 448525 | -0.00862 | -0.01137 | -0.00587 | 7.99E-10 | LINEAR | Platelet crit |
| 30760 | 403444 | -0.00872 | -0.01151 | -0.00594 | 8.02E-10 | LINEAR | HDL cholesterol |
| 23122 | 454121 | 0.005598 | 0.003808 | 0.007388 | 8.83E-10 | LINEAR | Arm predicted mass (right) |
| 23125 | 454047 | 0.005706 | 0.003878 | 0.007535 | 9.54E-10 | LINEAR | Arm fat-free mass (left) |
| 104460 | 64886 | 0.046953 | 0.031821 | 0.062084 | 1.18E-09 | ORDERED-LOGISTIC | Banana intake |
| 23121 | 454128 | 0.005537 | 0.003741 | 0.007332 | 1.50E-09 | LINEAR | Arm fat-free mass (right) |
| 20107#10 | 380210/19243(399453) | 0.044616 | 0.030098 | 0.059131 | 1.70E-09 | LOGISTIC-BINARY | Illnesses of father: Alzheimer's disease/dementia |
| 20611 | 171919 | -0.02531 | -0.03363 | -0.01699 | 2.52E-09 | ORDERED-LOGISTIC | Liking for beef steak |
| 6177#2 | 157527/51946(209473) | 0.031342 | 0.020974 | 0.04171 | 3.12E-09 | LOGISTIC-BINARY | Medication for cholesterol, blood pressure or diabetes: Blood pressure medication |
| 30870 | 440472 | -0.00855 | -0.01142 | -0.00569 | 4.79E-09 | LINEAR | Triglycerides |
| 20003#1141191044 | 443353/18921(462274) | -0.04404 | -0.0588 | -0.02929 | 4.91E-09 | LOGISTIC-BINARY | Treatment/medication code: levothyroxine sodium |
| 3085 | 40562 | 0.027783 | 0.018468 | 0.037098 | 5.08E-09 | LINEAR | Heel Broadband ultrasound attenuation (BUA), manual entry |
| 2237 | 462049 | -0.02113 | -0.02823 | -0.01403 | 5.39E-09 | ORDERED-LOGISTIC | Plays computer games |
| 1970 | 343768/106557(450325) | -0.02058 | -0.0275 | -0.01367 | 5.47E-09 | LOGISTIC-BINARY | Nervous feelings |
| 20628 | 172951 | -0.02485 | -0.03323 | -0.01647 | 6.18E-09 | ORDERED-LOGISTIC | Liking for butter on bread |
| 5134 | 83232 | 0.019381 | 0.012783 | 0.025979 | 8.58E-09 | LINEAR | 6mm strong meridian (left) |
| 23130 | 453838 | 0.005262 | 0.003466 | 0.007057 | 9.23E-09 | LINEAR | Trunk predicted mass |
| 1930 | 259332/195272(454604) | -0.01747 | -0.02345 | -0.01149 | 1.04E-08 | LOGISTIC-BINARY | Miserableness |
| 2986 | 18636/2591(21227) | -0.12346 | -0.16588 | -0.08113 | 1.13E-08 | LOGISTIC-BINARY | Started insulin within one year diagnosis of diabetes |
| 23129 | 453883 | 0.005248 | 0.003445 | 0.00705 | 1.16E-08 | LINEAR | Trunk fat-free mass |
| 20749 | 171670 | 0.024211 | 0.015882 | 0.032541 | 1.22E-08 | ORDERED-LOGISTIC | Liking for working up a sweat |
| 20650 | 172836 | -0.02415 | -0.03249 | -0.0158 | 1.45E-08 | ORDERED-LOGISTIC | Liking for curry |
| 30750 | 440650 | 0.008134 | 0.005315 | 0.010953 | 1.56E-08 | LINEAR | Glycated haemoglobin (HbA1c) |
| 41272#J183 | 443256/19085(462341) | -0.04202 | -0.05661 | -0.02745 | 1.61E-08 | LOGISTIC-BINARY | Operative procedures - OPCS4: J18.3 Total cholecystectomy NEC |
| 1618 | 76476/158981(235457) | 0.026314 | 0.017171 | 0.035458 | 1.69E-08 | LOGISTIC-BINARY | Alcohol usually taken with meals |
| 4079 | 435791 | 0.008369 | 0.00546 | 0.011279 | 1.72E-08 | LINEAR | Diastolic blood pressure, automated reading |
| 23100 | 453513 | 0.008046 | 0.005243 | 0.010849 | 1.85E-08 | LINEAR | Whole body fat mass |
| 20720 | 172851 | -0.02385 | -0.03218 | -0.01552 | 2.00E-08 | ORDERED-LOGISTIC | Liking for savoury biscuits |
| 20694 | 173068 | -0.02373 | -0.03202 | -0.01544 | 2.02E-08 | ORDERED-LOGISTIC | Liking for orange juice |
| 22680 | 43888 | 0.024587 | 0.01592 | 0.033254 | 2.71E-08 | LINEAR | Mean carotid IMT (intima-medial thickness) at 240 degrees |
| 50 | 461299 | -0.00568 | -0.00769 | -0.00367 | 3.07E-08 | LINEAR | Standing height |
| 1379 | 459622 | -0.01591 | -0.02155 | -0.01027 | 3.25E-08 | ORDERED-LOGISTIC | Lamb/mutton intake |
| 1369 | 460670 | -0.01512 | -0.02052 | -0.00971 | 4.22E-08 | ORDERED-LOGISTIC | Beef intake |
| 20680 | 173181 | -0.02303 | -0.03131 | -0.01475 | 4.99E-08 | ORDERED-LOGISTIC | Liking for jam |
| 5096 | 95798 | 0.017151 | 0.010971 | 0.02333 | 5.34E-08 | LINEAR | 3mm weak meridian (left) |
| 41200#J183 | 444146/18195(462341) | -0.04098 | -0.0559 | -0.02606 | 7.29E-08 | LOGISTIC-BINARY | Operative procedures - main OPCS4: J18.3 Total cholecystectomy NEC |
| 5097 | 83232 | 0.018072 | 0.01146 | 0.024683 | 8.48E-08 | LINEAR | 6mm weak meridian (left) |
| 6179#100 | 198720/262281(461001) | -0.01631 | -0.02229 | -0.01033 | 9.00E-08 | LOGISTIC-BINARY | Mineral and other dietary supplements |
| 30720 | 440792 | -0.00728 | -0.00994 | -0.00461 | 9.05E-08 | LINEAR | Cystatin C |
| 20643 | 171696 | -0.0249 | -0.03406 | -0.01575 | 9.79E-08 | ORDERED-LOGISTIC | Liking for coffee with sugar |
| 20718 | 170773 | 0.022517 | 0.014209 | 0.030825 | 1.08E-07 | ORDERED-LOGISTIC | Liking for sardines |
| 4100 | 145961 | 0.011847 | 0.007419 | 0.016276 | 1.58E-07 | LINEAR | Ankle spacing width (left) |
| 2000 | 231682/211872(443554) | -0.01595 | -0.02192 | -0.00999 | 1.59E-07 | LOGISTIC-BINARY | Worry too long after embarrassment |
| 20723 | 171626 | 0.022123 | 0.01379 | 0.030456 | 1.95E-07 | ORDERED-LOGISTIC | Liking for smoked fish |
| 1920 | 247007/204239(451246) | -0.01574 | -0.02167 | -0.00981 | 1.97E-07 | LOGISTIC-BINARY | Mood swings |
| 2654-7 | 81255/240998 | 0 | 0 | 0 | 2.26E-07 | MULTINOMIAL-LOGISTIC | Non-butter spread type details |
| 20744 | 173102 | -0.02189 | -0.03019 | -0.01359 | 2.37E-07 | ORDERED-LOGISTIC | Liking for white rice |
| 6153#100 | 77316/172173(249489) | -0.02269 | -0.03138 | -0.01401 | 3.00E-07 | LOGISTIC-BINARY | Medication for cholesterol, blood pressure, diabetes, or take exogenous hormones |
| 20663 | 173023 | 0.023933 | 0.014723 | 0.033142 | 3.49E-07 | ORDERED-LOGISTIC | Liking for fruit |
| 30150 | 447726 | 0.014298 | 0.00879 | 0.019806 | 3.62E-07 | ORDERED-LOGISTIC | Eosinophill count |
| 20003#1141194794 | 436543/25731(462274) | 0.032924 | 0.020188 | 0.045658 | 4.03E-07 | LOGISTIC-BINARY | Treatment/medication code: bendroflumethiazide |
| 22677 | 44215 | 0.022249 | 0.013615 | 0.030884 | 4.42E-07 | LINEAR | Mean carotid IMT (intima-medial thickness) at 210 degrees |
| 22681 | 43888 | 0.022276 | 0.01357 | 0.030982 | 5.32E-07 | LINEAR | Maximum carotid IMT (intima-medial thickness) at 240 degrees |
| 20003#1140868226 | 400641/61633(462274) | 0.022433 | 0.013656 | 0.031209 | 5.45E-07 | LOGISTIC-BINARY | Treatment/medication code: aspirin |
| 6153#1 | 217949/31540(249489) | 0.031416 | 0.019122 | 0.043708 | 5.47E-07 | LOGISTIC-BINARY | Medication for cholesterol, blood pressure, diabetes, or take exogenous hormones: Cholesterol lowering medication |
| 1389 | 459780 | -0.01445 | -0.0201 | -0.00879 | 5.53E-07 | ORDERED-LOGISTIC | Pork intake |
| 22679 | 43888 | 0.022539 | 0.013676 | 0.031402 | 6.24E-07 | LINEAR | Minimum carotid IMT (intima-medial thickness) at 240 degrees |
| 5099 | 95808 | 0.015686 | 0.009501 | 0.021871 | 6.69E-07 | LINEAR | 3mm weak meridian (right) |
| 6179#1 | 315393/145608(461001) | 0.016006 | 0.009679 | 0.022333 | 7.12E-07 | LOGISTIC-BINARY | Mineral and other dietary supplements: Fish oil (including cod liver oil) |
| 20676 | 163536 | 0.021389 | 0.012914 | 0.029864 | 7.54E-07 | ORDERED-LOGISTIC | Liking for herring |
| 20740 | 173167 | -0.02069 | -0.02895 | -0.01242 | 9.35E-07 | ORDERED-LOGISTIC | Liking for vinegar |
| 20716 | 173180 | -0.02057 | -0.0288 | -0.01234 | 9.63E-07 | ORDERED-LOGISTIC | Liking for salty foods |
| 20674 | 171820 | -0.02081 | -0.02914 | -0.01248 | 9.77E-07 | ORDERED-LOGISTIC | Liking for ham |
| 6154#1 | 392678/64489(457167) | 0.021483 | 0.012869 | 0.030097 | 1.02E-06 | LOGISTIC-BINARY | Medication for pain relief, constipation, heartburn: Aspirin |
| 20710 | 172346 | -0.02122 | -0.02978 | -0.01266 | 1.17E-06 | ORDERED-LOGISTIC | Liking for regular (non-diet) fizzy drinks |
| 20727 | 173101 | -0.02038 | -0.02866 | -0.0121 | 1.41E-06 | ORDERED-LOGISTIC | Liking for spicy foods |
| 1990 | 369270/78324(447594) | -0.01905 | -0.02681 | -0.0113 | 1.47E-06 | LOGISTIC-BINARY | Tense / 'highly strung' |
| 20617 | 168294 | -0.02111 | -0.02972 | -0.01249 | 1.56E-06 | ORDERED-LOGISTIC | Liking for bitter/ale |
| 20627 | 167168 | -0.02056 | -0.02897 | -0.01214 | 1.68E-06 | ORDERED-LOGISTIC | Liking for burn of spicy foods |
| 30140 | 447726 | -0.00713 | -0.01006 | -0.00421 | 1.70E-06 | LINEAR | Neutrophill count |
| 2149 | 378595 | 0.014627 | 0.008596 | 0.020658 | 2.00E-06 | ORDERED-LOGISTIC | Lifetime number of sexual partners |
| 6164#2 | 237704/222286(459990) | 0.014178 | 0.008329 | 0.020027 | 2.02E-06 | LOGISTIC-BINARY | Types of physical activity in last 4 weeks: Other exercises (eg: swimming, cycling, keep fit, bowling) |
| 2139 | 406137 | -0.0072 | -0.01018 | -0.00422 | 2.17E-06 | LINEAR | Age first had sexual intercourse |
| 4119 | 145920 | 0.010853 | 0.006353 | 0.015353 | 2.28E-06 | LINEAR | Ankle spacing width (right) |
| 20670 | 172351 | -0.01994 | -0.02821 | -0.01167 | 2.31E-06 | ORDERED-LOGISTIC | Liking for going to the pub |
| 30520 | 448037 | -0.00697 | -0.00986 | -0.00407 | 2.34E-06 | LINEAR | Potassium in urine |
| 20696 | 172999 | -0.02014 | -0.02851 | -0.01178 | 2.38E-06 | ORDERED-LOGISTIC | Liking for pasta |
| 22676 | 44215 | 0.02118 | 0.012379 | 0.029982 | 2.40E-06 | LINEAR | Minimum carotid IMT (intima-medial thickness) at 210 degrees |
| 22678 | 44215 | 0.020814 | 0.012121 | 0.029506 | 2.70E-06 | LINEAR | Maximum carotid IMT (intima-medial thickness) at 210 degrees |
| 20683 | 171928 | -0.02006 | -0.02844 | -0.01168 | 2.72E-06 | ORDERED-LOGISTIC | Liking for lamb |
| 20681 | 170625 | 0.020001 | 0.011643 | 0.028359 | 2.73E-06 | ORDERED-LOGISTIC | Liking for kiwi fruit |

MD: Mediterranean diet; GRS: genetic risk score

**Supplementary material 6 UKB self-reported ethnic background result: observational PheWAS vs MR-PheWAS**

| Self-reported ethnic background | n | Observational MD score β (95% CI) | P | MD GRS β (95% CI) | P |
| --- | --- | --- | --- | --- | --- |
| Overall association | **460,940** | **—** | **6.17 × 10⁻⁶⁶** | **—** | 0.083 |
| British — reference | **429,057** | **Reference** | **—** | **Reference** | **—** |
| Any other white background | 15,576 | **0.135 (0.119, 0.152)** | **<0.001** | 0.005 (−0.016, 0.025) | 0.653 |
| Irish | 12,677 | 0.003 (−0.015, 0.022) | 0.707 | 0.010 (−0.014, 0.033) | 0.409 |
| Other ethnic group | 1,677 | **0.192 (0.143, 0.240)** | **1.64 × 10⁻¹⁴** | 0.004 (−0.059, 0.067) | 0.899 |
| Any other mixed background | 508 | **0.121 (0.032, 0.209)** | **0.0075** | 0.077 (−0.018, 0.173) | 0.112 |
| White | 536 | −0.045 (−0.132, 0.043) | 0.315 | −0.075 (−0.160, 0.011) | 0.087 |
| White and Asian | 331 | 0.105 (−0.005, 0.214) | 0.061 | 0.139 (−0.009, 0.287) | 0.065 |
| White and Black Caribbean | 232 | **−0.140 (−0.271, −0.009)** | **0.036** | **−0.265 (−0.485, −0.045)** | **0.018** |
| Any other Asian background | 175 | 0.299 (0.149, 0.450) | 9.90 × 10⁻⁵ | 0.079 (−0.112, 0.269) | 0.419 |
| White and Black African | 110 | −0.105 (−0.294, 0.084) | 0.278 | −0.104 (−0.348, 0.140) | 0.404 |
| Mixed | 27 | −0.107 (−0.491, 0.278) | 0.586 | 0.031 (−0.365, 0.426) | 0.879 |
| Indian | 22 | 0.323 (−0.104, 0.751) | 0.138 | −0.081 (−0.558, 0.397) | 0.741 |
| Caribbean | 12 | 0.027 (−0.545, 0.599) | 0.926 | −0.698 (−1.434, 0.038) | 0.063 |

**Supplementary material 7 Effect estimates of identified independent SNPs of adherence to the MD before and after reassessment**

|  |  |  |  |  | **GWAS ( BC cases included)** | | |  |  | **GWAS (BC cases excluded)** | |  |  |  |
| --- | --- | --- | --- | --- | --- | --- | --- | --- | --- | --- | --- | --- | --- | --- |
| **SNP** | **CHR** | **Position** | **A1** | **OA** | **A1_FREQ.x** | **N.x** | **BETA.x** | **SE.x** | **F.x** | **A1_FREQ.y** | **N.y** | **BETA.y** | **SE.y** | **F.y** |
| **rs4650107** | 1 | 71858329 | C | T | 0.4456 | 336949 | -0.0175 | 0.0024 | 52.84 | 0.4451 | 320766 | -0.0175 | 0.0025 | 50.97 |
| **rs66495454** | 1 | 72748567 | GTCCT | G | 0.3785 | 336949 | 0.0213 | 0.0025 | 74.58 | 0.3769 | 320353 | 0.0221 | 0.0025 | 76.71 |
| **rs540395** | 2 | 45138444 | C | A | 0.3928 | 336949 | -0.0174 | 0.0024 | 50.70 | 0.3922 | 324020 | -0.0177 | 0.0025 | 50.78 |
| **rs9467505** | 6 | 25416318 | C | T | 0.1421 | 336949 | -0.0226 | 0.0034 | 43.54 | 0.1408 | 325014 | -0.0208 | 0.0035 | 35.68 |
| **rs10102807** | 8 | 9104590 | T | C | 0.3859 | 336949 | -0.0172 | 0.0024 | 49.21 | 0.3853 | 325550 | -0.0172 | 0.0025 | 47.80 |
| **rs11986122** | 8 | 10009949 | G | C | 0.4250 | 336949 | 0.0159 | 0.0024 | 43.24 | 0.4237 | 318399 | 0.0159 | 0.0025 | 41.52 |
| **rs4841411** | 8 | 10521890 | G | C | 0.4297 | 336949 | 0.0151 | 0.0024 | 39.43 | 0.4292 | 323792 | 0.0150 | 0.0024 | 37.39 |
| **rs4841466** | 8 | 10828909 | T | C | 0.4594 | 336949 | 0.0163 | 0.0024 | 45.93 | 0.4587 | 321318 | 0.0164 | 0.0024 | 45.05 |
| **rs6980884** | 8 | 11362275 | C | A | 0.4803 | 336949 | 0.0160 | 0.0024 | 44.40 | 0.4802 | 317206 | 0.0167 | 0.0025 | 46.48 |
| **rs920047** | 8 | 11087475 | A | G | 0.4889 | 336949 | -0.0156 | 0.0024 | 41.42 | 0.4873 | 299988 | -0.0157 | 0.0025 | 38.73 |
| **rs9650651** | 8 | 10267540 | A | C | 0.4109 | 336949 | 0.0173 | 0.0024 | 51.00 | 0.4106 | 323339 | 0.0170 | 0.0025 | 47.38 |
| **rs11395428** | 10 | 22054772 | C | CA | 0.2956 | 336949 | -0.0181 | 0.0026 | 48.22 | 0.2949 | 325966 | -0.0186 | 0.0027 | 49.45 |
| **rs12256551** | 10 | 21799726 | C | A | 0.3533 | 336949 | -0.0167 | 0.0025 | 44.36 | 0.3515 | 321133 | -0.0175 | 0.0026 | 47.31 |
| **rs1421085** | 16 | 53800954 | C | T | 0.4024 | 336949 | 0.0171 | 0.0024 | 49.82 | 0.4028 | 327586 | 0.0168 | 0.0025 | 46.45 |
| **rs429358** | 19 | 45411941 | C | T | 0.1565 | 336949 | 0.0295 | 0.0033 | 80.84 | 0.1564 | 327586 | 0.0287 | 0.0033 | 74.59 |
| **rs73288458** | 20 | 43433547 | G | C | 0.3099 | 336949 | 0.0175 | 0.0026 | 45.52 | 0.3073 | 317879 | 0.0176 | 0.0027 | 43.90 |
| CHR: chromosome; A1: effect allele; A1_FREQ : effect allele frequency;OA: non- effect allele; SE: standard error; N: number of participants; F: F statistics | | | | | | | | | | | | | | |
| .x: included BC cases; .y: excluded BC cases | | | | | | | | | | | | | |  |

**Supplementary material 8 One-sample MR results for BC risk**

| Outcome | Analysis | Coefficient β* | 95% CI lower | 95% CI upper | P-value |
| --- | --- | --- | --- | --- | --- |
| BC risk | GRS | −0.07 | −0.11 | −0.03 | 1.27e-03 |
| BC risk | GRS (BMI adjusted) | −0.06 | −0.10 | −0.03 | 1.14e-03 |
| BC risk | Unweighted GRS | −0.03 | −0.08 | 0.01 | 0.18 |

*β from linear instrumental-variable regression models (ivreg) represents the estimated risk difference in BC risk one standard deviation increase in the genetically predicted MD score.

BC: breast cancer; BMI: body mass index; CI: confidence interval; GRS: genetic risk score; MD: Mediterranean diet; MR: Mendelian randomization; SE: standard error.

**Supplementary material 9 Two-sample MR results for BC risk**

|  |  |  |  | **OR** | **95%CI_**  **Lower** | **95%CI_**  **Upper** | **p value** | **Q** | **Q_pval** | **Intercept** | **se** | **p value** |
| --- | --- | --- | --- | --- | --- | --- | --- | --- | --- | --- | --- | --- |
| Overall BC risk | z_MDFFQ | Inverse variance weighted | 16 | 0.34 | 0.18 | 0.64 | <0.01 | 165.53 | 3.92E-25 |  |  |  |
| Overall BC risk | z_MDFFQ | MR Egger | 16 | 3.36 | 0.06 | 181.73 | 0.56 | 151.32 | 1.93E-27 | -0.04 | 0.04 | 0.27 |
| Overall BC risk | z_MDFFQ | Weighted median | 16 | 0.45 | 0.32 | 0.63 | <0.01 |  |  |  |  |  |
| Overall BC risk | z_MDFFQ | Weighted mode | 16 | 0.42 | 0.27 | 0.66 | <0.01 |  |  |  |  |  |
|  |  |  |  | **OR** | **95%CI_**  **Lower** | **95%CI_**  **Upper** | **p value** | **Q** | **Q_pval** | **Intercept** | **se** | **p value** |
| ER+ BC risk | z_MDFFQ | Inverse variance weighted | 16 | 0.31 | 0.15 | 0.67 | <0.01 | 162.91 | 6.12E-25 |  |  |  |
| ER+ BC risk | z_MDFFQ | MR Egger | 16 | 4.13 | 0.04 | 471.19 | 0.57 | 150.35 | 6.44E-27 | -0.05 | 0.04 | 0.30 |
| ER+ BC risk | z_MDFFQ | Weighted median | 16 | 0.41 | 0.28 | 0.62 | <0.01 |  |  |  |  |  |
| ER+ BC risk | z_MDFFQ | Weighted mode | 16 | 0.41 | 0.24 | 0.70 | 0.01 |  |  |  |  |  |
| ER- BC risk | z_MDFFQ | Inverse variance weighted | 16 | 0.45 | 0.21 | 0.94 | 0.03 | 66.55 | 3.43E-08 |  |  |  |
| ER- BC risk | z_MDFFQ | MR Egger | 16 | 3.68 | 0.03 | 417.79 | 0.60 | 63.03 | 1.82E-08 | -0.04 | 0.04 | 0.39 |
| ER- BC risk | z_MDFFQ | Weighted median | 16 | 0.56 | 0.33 | 0.94 | 0.03 |  |  |  |  |  |
| ER- BC risk | z_MDFFQ | Weighted mode | 16 | 0.51 | 0.24 | 1.10 | 0.11 |  |  |  |  |  |

MR: Mendelian Randomization; OR: odds ratio; 95%CI: 95% confidence interval; MD: Mediterranean diet; SNPs: Single nucleotide polymorphisms; BC: Breast Cancer; ER: oestrogen receptor; z_MDFFQ: Standardised MD score generated from food frequency questionnaire; SE: standard error

**Supplementary material 10 Two-sample MR plots for BC risk**

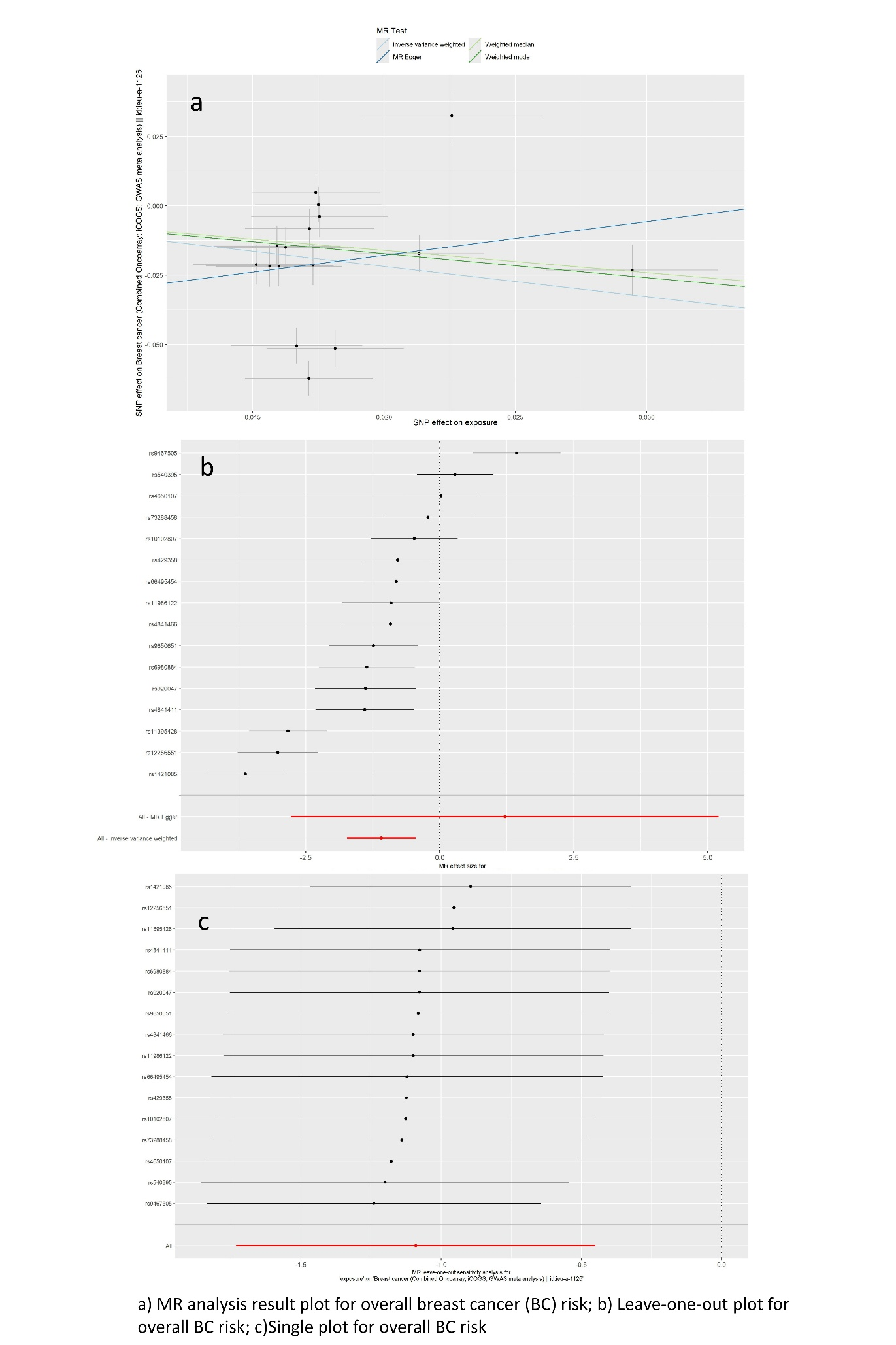

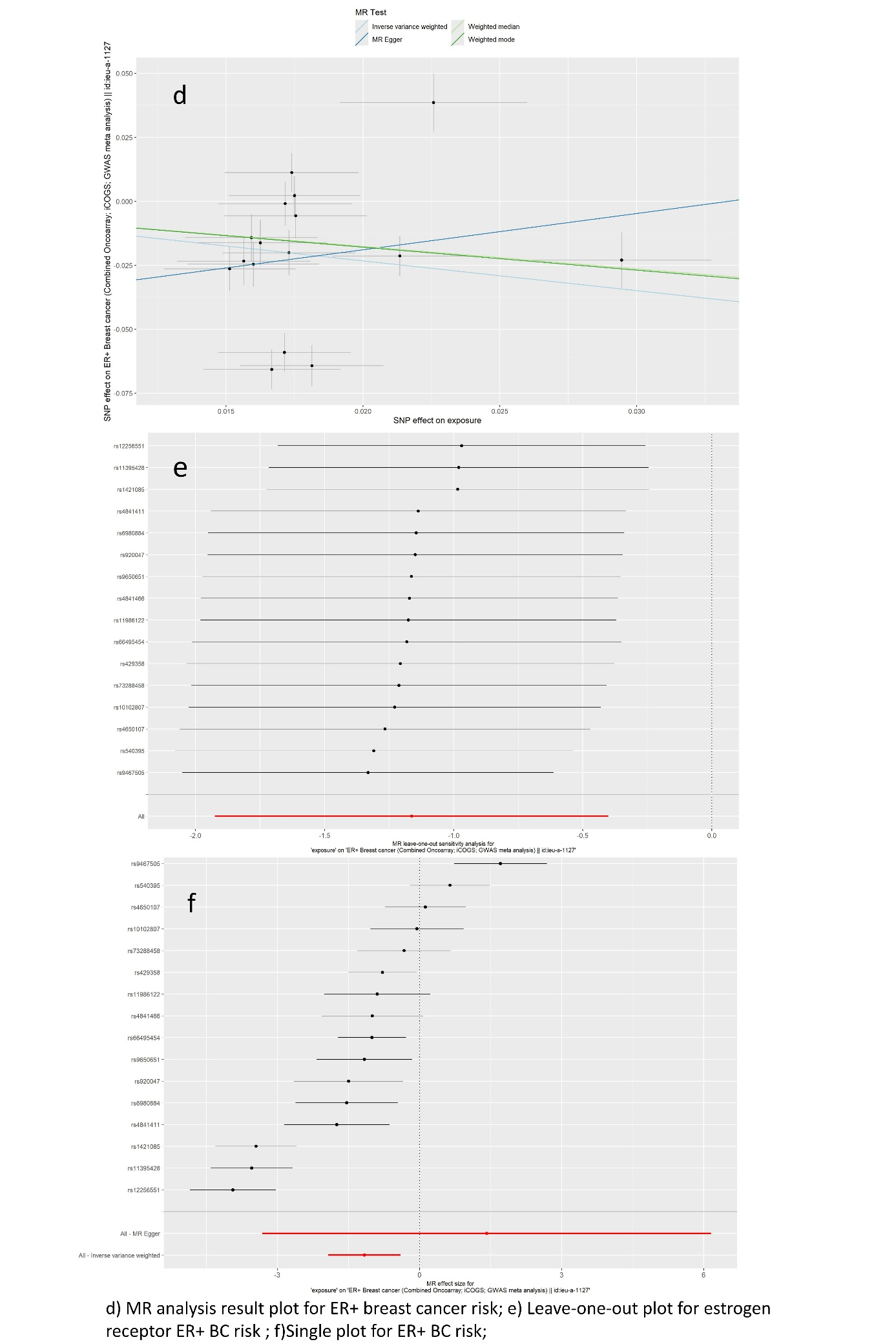

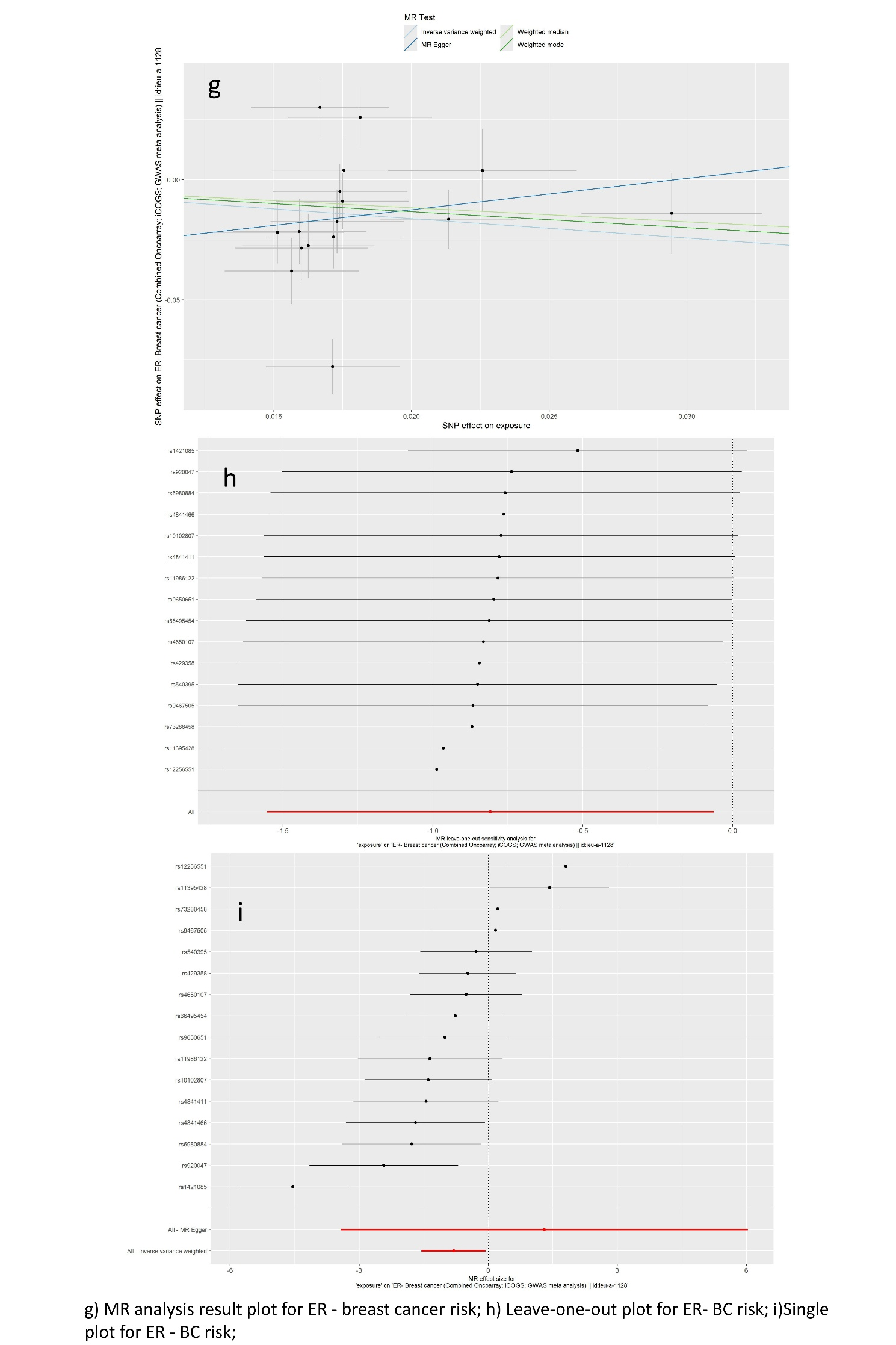
